# An adaptive clinical trial protocol of hyperimmune intravenous immunoglobulin that maintained high potency against SARS-CoV-2 during a period of viral evolution

**DOI:** 10.64898/2026.12.21.26371184

**Authors:** Stuart G. Turville, Anupriya Aggarwal, Madeeha Afzal, Peter Vandeberg, Charalampos D. Moschopoulos, Analia Mykietiuk, David M. Vock, Gary Collins, Jacqueline A. Nordwall, Lianne K. Siegel, Todd Willis, Elsa Mondou, Sally L. Ellis, Michael C. Wehrhahn, Elena Martinez, Andrew N. Ginn, Jen Kok, Vitali Sintchenko, Rebecca J. Rockett, Ben Murrell, Michael R. Holbrook, Robin L. Dewar, Weizhong Chang, Brad T. Sherman, Venkatachala Natarajan, Allison Hazen, Jeroen L. Highbarger, Perrine Lallemand, Mamta K. Jain, Jason D. Goldman, Indira Brar, Anchalee Avihingsanon, Weerawat Manosuthi, Methee Chayakulkeeree, Giota Touloumi, Alejandro Arenas-Pinto, Joseph Lutaakome, Roger Paredes, Tomas O. Jensen, Marie Helleberg, Lakshmi Chauhan, Pamela Garciadiego-Fossas, Lana Wahid, Kathryn Shaw-Saliba, Elizabeth S. Higgs, Anna L. Goodman, Wesley H. Self, Jens Lundgren, Sarah L. Pett, Amy C. Weintrob, Gail V. Matthews, Anthony D. Kelleher, Cavan Reilly, James D. Neaton, H. Clifford Lane, Jason V. Baker

## Abstract

**Background:** Rapid viral evolution during the COVID-19 pandemic created challenges for conducting clinical trials of antibody-based therapies. For a trial of hyperimmune anti-SARS-CoV-2 intravenous immunoglobulin (hIVIG), a novel adaptive protocol design was implemented along with integrated genotype-to-phenotype viral surveillance.

**Methods:** The Outpatient Treatment with Anti-Coronavirus Immunoglobulin (OTAC) trial (NCT04910269) was a double-blind, placebo-controlled, international trial that evaluated the efficacy and safety of hIVIG. During the trial, the protocol was modified with adaptive design features to update hIVIG formulations and monitor potency against emerging variants. Whole genome sequencing (WGS) identified variant lineages from participant specimens and a real-world viral isolate biobank. Real-time live-virus neutralization testing of hIVIG was performed against biobanked isolates and used to estimate variant-specific and participant-specific neutralization. Novel cell lines were also developed to adapt neutralization testing methods to shifts in viral tropism.

**Results:** The trial enrolled 740 participants from 2021-2026 under three protocol versions (V), when circulating SARS-CoV-2 variants included Delta, early Omicrons, XBB, and JN.1 lineages. Protocol V3.0 incorporated adaptive design features that avoided regulatory pauses while using three different hIVIG formulations and maintained neutralization potency as new variants emerged. Protocol V3.0 enrolled 69% of total trial participants (n=510) with global representation (20% in U.S., 17% Latin/South America, 27% Europe, 12% sub-Saharan Africa, and 25% Asia/Australia). Estimates of variant-specific hIVIG potency demonstrated that 84% of V3.0 participants received doses exceeding neutralization targets, compared to 14% under conduct of protocols V1.0 and V2.0 prior to incorporating adaptive features. Utilization of the viral isolate biobank reduced timelines for neutralization testing to <1 week after an emerging variant was targeted. Variant-specific neutralization estimates of study hIVIG were approximately 10-fold compared to commercial IVIG, and successive hIVIG formulations further increased breadth.

**Conclusions:** We developed an adaptive protocol design for studying antibody-based therapy in a clinical trial that updates and monitors hIVIG potency and integrated viral surveillance to support real-time neutralization testing of emerging variants. Viral evolution also emphasized the importance of adapting neutralization testing methods and translating hIVIG potency into variant- and participant-specific estimates. This framework provides a model for evaluating passive immunotherapies in future pandemics of evolving pathogens.

## INTRODUCTION

Passive immune therapy is a valuable clinical strategy to augment the host immune response even before a pathogen has been identified ^2^. In the context of the COVID-19 pandemic, antibody passive immune therapy included monoclonal antibodies (MAb), COVID-19 convalescent plasma (CCP), and hyperimmune intravenous immunoglobulin (hIVIG), each with advantages and limitations for use as prevention and/or treatment strategies.

MAbs targeting SARS-CoV-2 spike (S) protein demonstrated high potency and clinical efficacy when given early in acute COVID-19, but they have a low barrier to pathogen resistance.^3–6^ CCP can be rapidly available, but the neutralizing potency is substantially lower than MAbs and titers are highly variable between donor units, with data on clinical efficacy correspondingly mixed.^7–12^ Durability of neutralization activity can also be a key limitation of antibody immune therapies during pathogen evolution.^1,13,14^ The emergence and evolution of SARS-CoV-2 Omicron variants, in particular, was associated with S-protein mutations in the receptor binding domain (RBD) and a profound reduction in the neutralization activity of MAbs during the Omicron era^13^ (**Figure S1A & B**).

Anti-SARS-CoV-2 hIVIG has potential to be a more responsive treatment strategy when both a novel virus and the host immune response are evolving. hIVIG is purified Immunoglobulin G (IgG) pooled from multiple donors, creating a more consistent and standardized polyclonal product with high neutralizing titers. Thus, hIVIG not only reflects the wide breadth of population immunity, but it incorporates the maturation of population immunity as new lots are manufactured from contemporary donor plasma over time. Finally, plasma used for hIVIG can be enriched from donors with both high titers and increased variant breadth (e.g. following variant specific vaccine boosters), to further mitigate risk for immune escape.

The Outpatient Treatment with Anti-Coronavirus Immunoglobulin (OTAC) trial was designed as a randomized placebo-controlled clinical trial to evaluate the clinical efficacy of anti-SARS-CoV-2 hIVIG given early during acute COVID-19. Successful conduct of the trial required the development and implementation of adaptive design methods to address key challenges when studying antibody-based therapy during a period of viral evolution. These included approaches to update hIVIG potency, to conduct real-time viral surveillance of community isolates and neutralization testing during the trial, to adapt methods for live virus assays as viral tropism evolved, and ultimately (after analysis of stored specimens) provided neutralization estimates for a given hIVIG dose specific to each participant given their infecting variant. Here we detail key features of the methodologic framework developed to address these challenges and support the conduct of the OTAC clinical trial from 2021-2026.

## METHODS

### hIVIG manufacturing and formulations used during the OTAC trial

#### i. hIVIG Manufacturing

For trial hIVIG formulations, plasma donations were collected by plasmapheresis in U.S. centers. All units met U.S. federal requirements for source plasma, were screened for common blood-borne viruses, and were tested for anti-SARS-CoV2 IgG levels.^15,16^ Plasma units were pooled and subjected to alcohol fractionation and caprylate/chromatography purification, resulting in highly purified IgG solutions formulated at 10% (w/v) protein with glycine at a low pH. The manufacturing process for study hIVIG is identical to that used for the commercial IVIG preparation Gamunex immune globulin.^15–17^ Further details of plasma selection and manufacturing are outlined in the supplemental methods.

#### ii. Four hIVIG formulations were used in OTAC trial

To maintain hIVIG potency over time, plasma used for hIVIG formulations consisted of four distinct plasma collection campaigns (Outlined in schematics for Fig. 3 A. and B.), each representing the accumulation of population immunity, as follows:

- **2020-UNVAX hIVIG** (26 lots manufactured): Prior to availability of SARS-CoV-2 vaccines, plasma titers were driven by natural infection alone.^18^ All donors had confirmed laboratory evidence of SARS-CoV-2 infection in early 2020 and plasma units exceeded the upper range of the VITROS Anti-SARS-CoV-2 IgG test (Ortho-Clinical Diagnostics, Rochester, New York).
- **2021-VAX hIVIG** (4 lots manufactured): Donor plasma collection occurred following peak vaccination (ancestral strain) in the U.S. between April to May 2021. Plasma units were selected first by exceeding the VITROS upper range, and among those units a second selection was applied by pre-diluted VITROS or Abbott (Architect SARS-CoV-2 IgG assay, Abbott Ireland, Diagnostics Division, Finisklin Business Park, Sligo, Ireland) testing — assays with a higher dynamic range. This two-step selection identified a very high-titer subset of plasma units.
- **2023-VAX hIVIG** (2 lots manufactured): Donor plasma collection occurred following booster vaccines (targeting XBB.1.5) between October 2023 to January 2024. The same two-step selection process was applied to identify very-high titer plasma units.
- **2024-VAX hIVIG** (1 lot manufactured): Donor plasma collection occurred following booster vaccines (targeting KP.2 or JN.1 sub lineages) between November 2024 to January 2025. The same two-step selection process was applied to identify very-high titer plasma units.

#### iii. Protocol version and hIVIG formulations

In response to the emergence of variants with increasing immune evasion during trial conduct, the OTAC protocol was first modified to change from UNVAX- to VAX-hIVIG with higher neutralizing titers, and subsequently updated with adaptive features to allow multiple updates to study hIVIG formulation over time.

- **Protocol V1.0** (issued April 2021): study hIVIG was exclusively 2020-UNVAX, infused at 300mL dose. Enrollment into V1.0 stopped based on expiry dates of hIVIG lots at individual sites between September and December 2022, after which sites transitioned to protocol V2.0.
- **Protocol V2.0** (issued August 2022): study hIVIG used under this protocol was exclusively 2021-VAX, infused at a reduced volume of 50mL dose motivated by the very high potency against variants at the time.
- **Protocol V3.0** (issued March 2023): multiple formulations of hIVIG were used including 2021-VAX, 2023-VAX and 2024-VAX. The infusion volume could also vary (50-300mL) as informed by methods to estimate variant-specific neutralization thresholds (see below). Use of 2021-VAX lots were stopped in November 2024 when potency to circulating variants fell below protocol thresholds, but both 2023- and 2024-VAX lots were used through study termination once they entered.

The adaptive design feature introduced with Protocol V3.0 updated the study hIVIG lots without interrupting active protocol conduct, and then specifying criteria for removing hIVIG lots based on potency as estimated by variant-specific neutralization thresholds (see below). Enrollment could then be paused if hIVIG formulations had low potency for circulating variants, then resumed when new hIVIG formulations with higher potency entered study. Decisions on use of each study hIVIG formulation and infusion volume were made centrally based on pre-specified criteria within Protocol V3.0 and were consistent across sites. Through this process, formulations could be exchanged as new variants emerged without interrupting active protocol conduct for regulatory approvals of a revised protocol. Further details study hIVIG distribution and blinding are outlined in the supplemental methods and Protocol V3.0 (section 2.3.2.3).

### Study viral biobank of primary SARS-CoV-2 isolates procured from community surveillance

To support adaptive design features that required monitoring hIVIG potency against variants, methods were developed to procure and cryopreserve clinical swabs. A de facto study viral biobank was created reflecting all major circulating variants, which could be accessed to analyze any selected isolate during the trial Viral swabs were obtained by two methods. From 2020-2022, remnant positive swabs were obtained from consolidated New South Wales (NSW) quarantine testing of returning international travellers.^19^ This process combined diagnostic testing, genomic surveillance and viral cultures, prior to the re-opening of international borders in Australia in 2022. From 2023-2026, this viral surveillance strategy changed with the continued emergence of divergent Omicron lineages. First, the widespread use of rapid antigen tests reduced the availability of remnant swabs from SARS CoV-2 PCR testing. Second, variant waves were marked by the lack of a singular dominant variant, with the mix of variants varying globally.^20^ In response, we partnered with a diagnostic pathology provider (Douglass Hanly Moir Pathology [DHM]) to obtain remnant positive patient swabs from a network of >500 collection testing sites. SARS-CoV-2 positive swabs were selected by a diagnostic PCR cycle threshold less than 20, and sampling was randomised across the network to decrease the potential for isolating a singular variant cluster.

### Modelling lineage dynamics to anticipate variants that will drive community transmission

Adaptive design features of Protocol V3.0 required accurate estimates of which variants would come to dominate global circulation. Estimates of individual SARS-CoV-2 variant growth advantage were based on aggregate global sequencing. Population based growth trajectories were established using open-source available bulk GISAID “flat file” downloads. The utility of these bulk sequence downloads established global and regional growth trajectories, in addition to key Spike polymorphisms that accumulated within emerging variants over time. Lineage dynamics were then modelled using a Bayesian multinomial logistic regression over lineage counts and growth rates were modelled with a hierarchical approach and calculated as previously described.^20^

### Whole genome sequencing (WGS) of trial participants and surveillance network specimens

Laboratory work involving infectious SARS-CoV-2 was undertaken in biosafety level 3 (BSL-3/PC3) conditions under existing approved safety protocols and human ethics approvals for core laboratories at NIH Integrated Research Facility (IRF) and University of New South Wales (UNSW), respectively as outlined in approved ethics IREC5100. Ethics and IRB approvals are as per the NCT04910269 clinical protocol.

WGS was divided into two separate activities. The first utilized swabs collection from OTAC participants to determine the variant each participant acquired during the trial. The second identified viral variants from the study biobank reflecting community circulation. Detailed methodologies for participant variant sequencing, and biobanking and sequencing of remnant positive swabs from surveillance network are outlined in the supplemental methods.

### Live virus neutralization assay (LVNA) to test potency of hIVIG

#### i. Cell culture

Generation of clonal cell lines and use herein are detailed in full as previously described ^1,19,21,22^ and outlined in expanded supplementary methods. Cell names and characteristics are as follows:

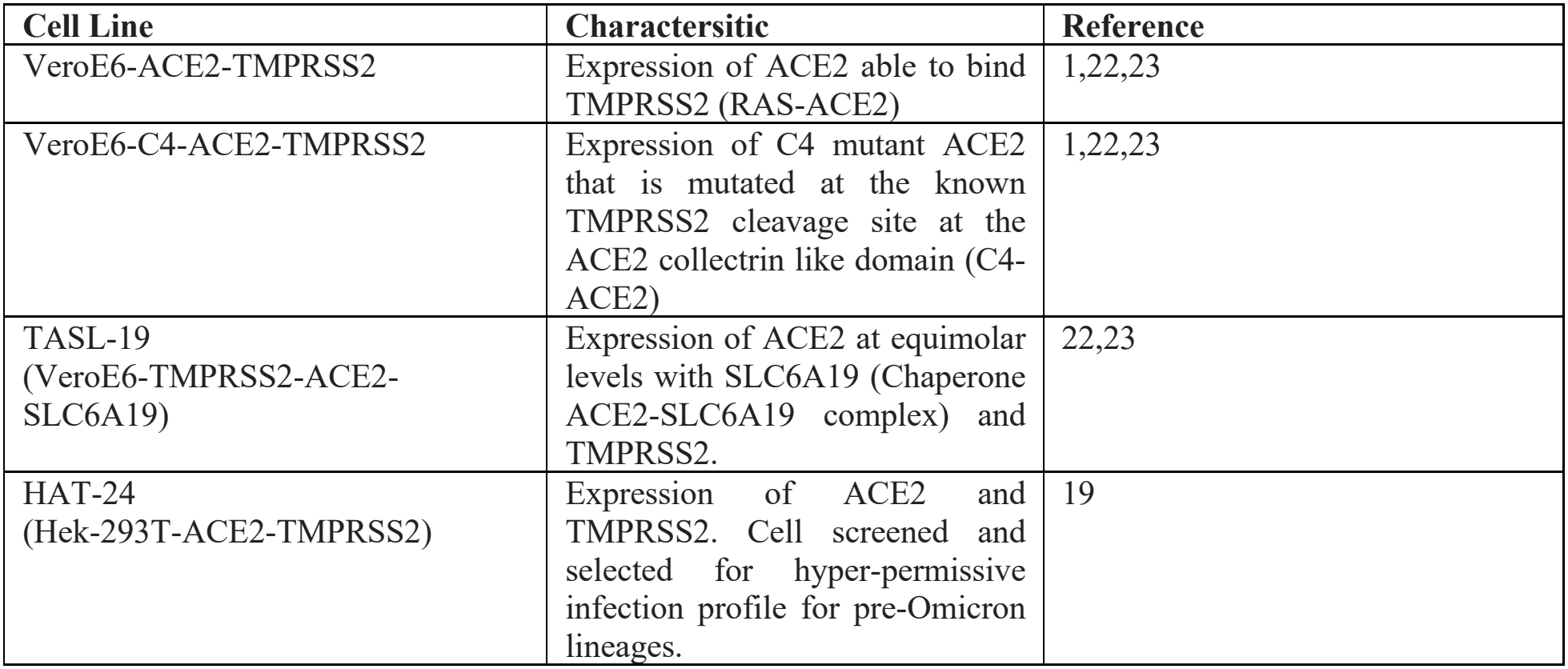

| **Cell Line** | **Charactersitic** | **Reference** |
|---|---|---|
| VeroE6-ACE2-TMPRSS2 | Expression of ACE2 able to bind TMPRSS2 (RAS-ACE2) | 1,22,23 |
| VeroE6-C4-ACE2-TMPRSS2 | Expression of C4 mutant ACE2 that is mutated at the known TMPRSS2 cleavage site at the ACE2 collectrin like domain (C4-ACE2) | 1,22,23 |
| TASL-19<br>(VeroE6-TMPRSS2-ACE2-SLC6A19) | Expression of ACE2 at equimolar levels with SLC6A19 (Chaperone ACE2-SLC6A19 complex) and TMPRSS2. | 22,23 |
| HAT-24<br>(Hek-293T-ACE2-TMPRSS2) | Expression of ACE2 and TMPRSS2. Cell screened and selected for hyper-permissive infection profile for pre-Omicron lineages. | 19 |

#### ii. Viral expansions and titrations

Following sequencing, prioritised variants or variant matches to patient isolates were recalled from the biobank. From the biobank we expanded virus further as passage 3 viral stocks as follows: 5 x 10^6^ TASL-19 cells were infected at MOI = 0.025 in 0.5mls of M2 media for 30 minutes at 37^0^C. Cells were then transferred to a T-25 flask with 5mls of M2. After 24 hours the supernatant was collected, cleared and frozen as for passage 3 stocks. Passage 3 stocks were then titrated by serial dilution (1:5 series) in DMEM-5%FBS, transferred to either HAT-24 (a highly permissive SARS-CoV-2 clone) cells ^19^ or TASL-19 ^23^ live-stained with 5% v/v nuclear dye (Invitrogen, R37605) at 1.6 × 10^4^ cells/well or 0.5 x 10^4^ cells/well in 384-well plates respectively and incubated for either 20 hours (HAT-24) or 40 hours (TASL-19). Viral replication across both cell lines resulted in sigmoidal dose-dependent cell loss as previously described ^19,23^. Cell loss was then enumerated through live cell nuclei counts across the entire well of a 384 well plate using the IN Cell Analyzer 2500HS high-content microscope with 10x Objective (Nikon CFI Plan Apo 10x/0.45 NA air objective), four fields of view and 4×4 binning to reduce file size. Data were then analysed offline using INCarta analysis software (Cytiva, USA) with nuclei counting protocols developed using positive and negative (mock) viral controls. Data were normalized to generate sigmoidal dose–response curves (average counts for mock-infected controls = 100%, and average counts for highest viral concentration = 0%) and median Virus Effective (VE_50-_dilution that sustains 50% nuclei loss) values were obtained with GraphPad Prism software.

#### iii. Rapid, high-content SARS-CoV-2 microneutralisation assay with HAT-24 and TASL-19 cells

The R-20 high-content neutralisation assay was performed primarily using HAT-24 cells, as previously described ^19,24^. Upon the appearance of Omicron variants with the N679R polymorphism (eg. XFG and BA.3.2.2 sub-lineages in particular), cytopathic effects in the HAT-24 cell line were limited and for these latter isolates a modified protocol was established as follows for the permissive TASL19 line: 5 x10^3^ cells were seeded per well in a 384 well plate instead of 1.6 x10^4^/well ii) cell nuclei were enumerated at 40hpi instead of 20hpi. Cross-validation of neutralisations using TASL-19 versus HAT-24 cells was carried out with Ancestral with formulations used herein. In all cases there was no significant difference in using the TASL19 versus HAT-24 cells (data not shown). For both cell lines, IVIGs were serially diluted using a 1:2 series in DMEM-5% starting at 1:10 (dilution of samples tested against ancestral Clade A.2.2 started as 1:40). SARS-CoV-2 virus (diluted in the respective media) standardised to 2x VE_50_ was added to diluted samples and this virus-serum/antibody mixture was incubated at 37°C, 5% CO_2_ for 1 hour. 40 µL (in technical duplicates) was transferred to pre-plated nuclear stained HAT-24 cells (1.6 x10^4^/well) or TASL-19 (5 x10^3^/well) in 384-well plates. Plates were incubated for either 20 hours (HAT-24) or 40 hours (TASL-19), and cell nuclei enumerated using the IN Cell Analyzer 2500HS high-content microscope. The % neutralisation was calculated with the formula: %N = (D − (1 − Q)) × 100/D as previously described ^19,23^. “Q” is a well’s nuclei count divided by the average count for uninfected controls (defined as having 100% neutralisation) and D = 1 − Q for the average count of positive infection controls (defined as having 0% neutralisation). Sigmoidal dose–response curves and IC_50_ values (reciprocal dilution at which 50% neutralisation is achieved) were obtained with GraphPad Prism software. Assessments of neutralization activity during the trial utilized aggregate results from a minimum of three independent neutralization tests carried out on different days.

### Estimating variant- and participant-specific neutralization capacity of hIVIG formulations

#### i. Development of a variant-specific neutralization target for study hIVIG

Protocol V3.0 implemented a variant-specific neutralization estimate so that hIVIG potency could be assessed with respect to each new variant as they emerged. A metric called ‘neutralization capacity’ was defined as the 50% neutralizing titer (NT50) for a given variant (from LVNA testing) multiplied by the infusion volume of hIVIG administered (in Liters). Neutralization capacity was then expressed as arbitrary dose-units (DU=potency x volume), and protocol V3.0 set a neutralization capacity target of >200 DU. By way of example, an hIVIG formulation that was infused at 300mL would then require a variant-specific IC50 of >667 IU/ml (normalized to WHO standards as previously described ^1^); i.e., an IC50 titer of 667 IU/ml x 0.3L = 201 DU).

In protocol V3.0, study hIVIG neutralization capacity for new variants were estimated in real-time, by testing biobank viral isolates based on modeling growth dynamics (above). An hIVIG lot would then be pulled from sites in a given region if the neutralization capacity was <200 DU for a given variant, and that variant prevalence was also ≥40% for the region. The latter was never actioned as appearing variants that reached this threshold dominated globally across all clinical sites. While the neutralization capacity threshold (>200 DU) was arbitrary in absolute terms, it improved scientific rigor by setting a consistent high-potency target for hIVIG throughout the trial even as variants evolved.

#### ii. Estimating participant-specific neutralization activity for hIVIG administered in trial

the diversity of the study biobank was also utilized to estimate participant-specific hIVIG potency retrospectively, after variants were sequenced using stored participant specimens. The variant infecting each study participant was identified centrally via short-read WGS and then mapped to a biobank isolate that had undergone neutralization testing. Participant-to-biobank variant mapping was based on pre-determined rules (schema presented in **Figure S3)**. First, when available, a biobank isolate with the identical Pangolin variant to that of the participant was chosen. If an exact match was not present, the sequential prioritization included finding a biobank isolate with an exact Spike protein match or a match based on identical receptor binding domain (RBD) sequences, and if neither present, then a match was chosen based on a similar RBD sequence (changes that had limited impact to neutralization).

## RESULTS

### Performance of the OTAC trial protocol versions 1.0, 2.0 and 3.0

Enrolment into OTAC occurred from 2021 to 2026, included the three protocol versions (see methods), which covered 52 clinical sites in twelve countries. **Table 1** presents OTAC enrolment by protocol version, along with viral and study hIVIG differences. The frequency of predominant variants shifted from Delta to early Omicron for protocol V1.0 to later JN.1 lineages by V3.0. Protocol V1.0 and V2.0 each used a single hIVIG formulation, leading to loss of potency as new variants emerged and subsequent pauses to study enrolment while protocol updates underwent regulatory review. Over the 24 calendar months that OTAC operated under protocol V1.0 and 2.0, there were only 13 calendar months (54% of the total time elapsed) where >50% of participating sites were open to enrolment. Under V3.0, three different hIVIG formulations were used without interrupting enrolment for regulatory review, >50% of clinical sites were open for 39 calendar months (100% of total time elapsed), and 69% of trial population was enrolled overall. In V3.0, the majority of trial participants were infected with early and late JN.1 Omicron lineages under an adaptive protocol that seamlessly transitioned to updated hIVIG lots (Table 1).

**TABLE I:** OTAC Participants, Variant and hIVIG potency by Protocol Version.

| **Number (%)** | **Protocol V1.0** | **Protocol V2.0** | **Protocol V3.0** |
|---|---|---|---|
| **Total Enrolled** | **N=216** | **N=14** | **N=510** |
| **Enrollment by Region** |  |  |  |
| United States | 67 (31.0) | 9 (64.3) | 104 (20.4) |
| Latin/South America | 31 (14.4) | 4 (28.6) | 84 (16.5) |
| Europe | 107 (49.5) | 0 (0.0) | 135 (26.5) |
| Sub-Saharan Africa | 2 (0.9) | 0 (0.0) | 59 (11.6) |
| Southeast Asia & Australia | 9 (4.2) | 1 (7.1) | 128 (25.1) |
| **Disease Severity\*** |  |  |  |
| Mild illness or minor limitations | 179 (82.9) | 11 (78.6) | 434 (85.1) |
| Moderate illness and major limitations | 37 (17.1) | 3 (21.4) | 76 (14.9) |
| **Parent Lineage** |  |  |  |
| B.1.617.2 (Delta) | 31 (15.1) | 0 (0.0) | 0 (0.0) |
| BA.1/2/5 (early Omicron) | 169 (82.0) | 5 (38.5) | 0 (0.0) |
| BA.2.75 (XBBs) | 6 (2.9) | 8 (61.5) | 35 (8.6) |
| BA.2.86 (early JN.1s) | 0 (0.0) | 0 (0.0) | 246 (60.6) |
| XFG/NB.1.8.1 (late JN.1s) | 0 (0.0) | 0 (0.0) | 125 (30.8) |
| **hIVIG Manufacturing Campaign** | 2020-UNVAX | 2021-VAX | 2021- 2023- and 2024-VAX |
| Infusion volume administered (mL) | 300 | 50 | 300** |
| **hIVIG Neutralization Capacity\*\*\*** |  |  |  |
| Above target threshold (>200 DU) | 31 (14.3) | 2 (14.3) | 427 (83.7) |
| Below target threshold (≤200 DU) | 174 (80.6) | 11 (78.6) | 4 (0.8) |
| Unable to estimate (no WGS data) | 11 (5.1) | 1 (7.1) | 79 (15.5) |

*\*one participant was asymptomatic and two participants progressed to severe disease on enrollment day*
*\*\*protocol V3.0 allowed infusion volume to vary by potency (50-300mL), but all participants received 300mL*
*\*\*\*expressed as dose units (DU), estimated as volume of hIVIG x IC-50 for participant-specific variant*

### Coverage of the study viral biobank against the dominant circulating global variants

In Protocol V3.0, neutralization activity of hIVIG formulations against contemporary spreading variants needed to be determined close to real-time. Rapid procurement of viral isolates was a key challenge to support real-time neutralization testing. The study surveillance biobank (see methods) generated representative viral isolates with a high degree of overlap to variants circulating globally. **Figure 1A** plots a SARS-CoV-2 phylogenetic tree with biobank isolates (closed circles) overlaying isolates reported globally (Nextstrain). The study biobank reflects near complete coverage of global Nextstrain samples, with the only notable exception that Mu variant was not biobanked. The biobank was leveraged to procure and test any variant of interest during the trial.

**Figure 1.**
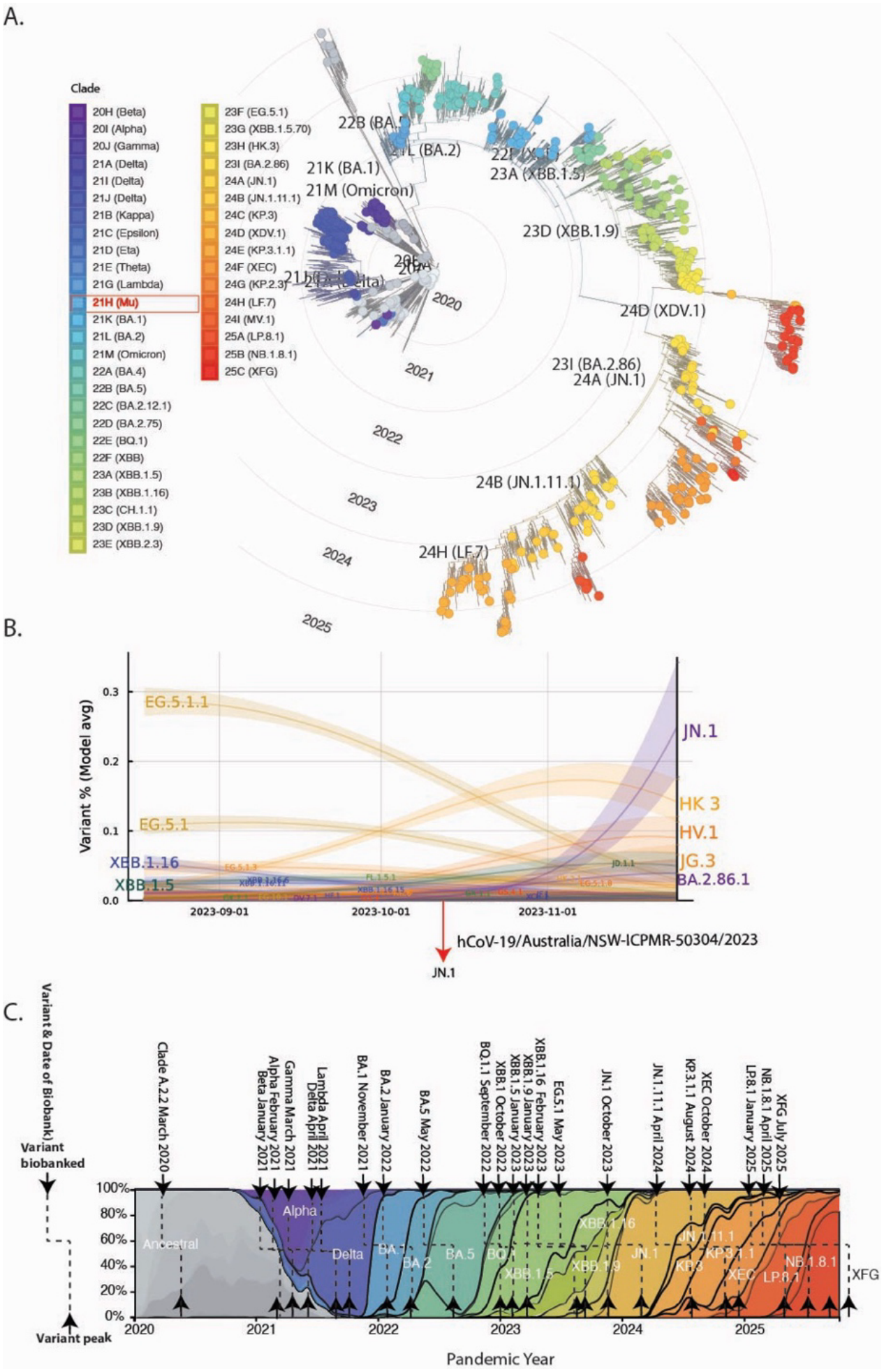
SARS-CoV2 variant surveillance, biobanking, and testing against study hIVIG in real-time during study. **A.** Variant biobank diversity over the course of the OTAC study. Phylogenetic tree (Nextstrain) is presented until October 2025, with global samples used to generate the base tree. Samples derived from NSW genomics surveillance in closed circles are then presented over this tree to demonstrate global variant coverage. Mu is highlighted in red as the only WHO VOC or VOI not biobanked. **B.** Growth rate estimates modelled with a hierarchical approach as previously described ^1^. **C.** Growth estimates and viral surveillance sustained variant isolate testing in real-time, with neutralization testing completed prior to a given variant establishing dominance in circulation. In the upper arrows, first isolates biobanked with the isolation date and respective GISAID database code. Lower panel arrows then indicate their dominance in the global community. Of note, continued viral surveillance and biobanking ensured testing was done prior to a variant dominating and thus informed periods where variants resistance to particular SARS-CoV-2 IVIG formulations was high.

### Modelling of lineage dynamics facilitated variant testing prior to peak global transmission

The wide diversity of viral biobank isolates was combined with genomic growth algorithms to inform selection of emerging variants for LVNA testing (**Figure 1 B&C**). Modelling of lineage dynamics (see methods) was used to estimate ‘variant growth ranking’ that predicted which variants would come to dominate circulation. This approach facilitated LVNA testing of variants prior to their regional and/or global dominance. Across the major variants that emerged during the trial, the time from emergence to establishing their peak global frequency was a mean 4.7 months (**Table S1**). Further, the time from growth trajectory prediction (via modelling) to the peak global frequency was a mean of 2.1 months (Table S1), which then provided a modest window for hIVIG formulation testing prior to variant dominance. In many instances, viral isolates were already biobanked prior to the variant growth ranking (Figure 1C) and viral isolates could be rapidly procured from the biobank for LVNA testing. This integrated approach ensured that during the conduct of protocol V3.0, LVNA testing of isolates occurred well in advance of those isolates becoming dominant in the global community (Figure 1C; upper arrows denote time variant was isolated; lower panel denotes when the same variant was dominant globally several weeks later). Results then informed pre-specified guidance (in protocol V3.0) on hIVIG formulation use and/or dosage for the trial during SARS-CoV-2 variant waves.

### Performance and optimization of LVNA testing in the face of shifting viral tropism

The efficacy for initial isolation and expansion of primary isolates was paramount to sustain the diversity of isolates for neutralization testing in the biobank. Over the course of the trial, this process was significantly challenged by the diversification of Omicron lineages when using only ACE2+TMPRSS2 expressing cell lines. In brief, SARS-CoV-2 uses the cellular protein ACE2 as a primary receptor and the proteases furin and TMPRSS2 for S-protein activation (**Figure 2A-F**). We previously identified the major factors that influenced Omicron replication beyond ACE2 and TMPRSS2^22,23^. Omicron lineages are highly dependent on conformations of ACE2 that are shielded from TMPRSS2 binding through forming heterodimers of dimers with one of two tissue specific protein solute carriers (SLC6A19 or SLC6A20; referred to as Chaperone ACE2)^25,26^ (Figure 2A-F). ACE2 conformations that don’t complex with the Chaperone ACE2 are then available for TMPRSS2 binding, which negatively regulates ACE2 shedding by the Renin Angiotensin System (RAS) (referred to as RAS-ACE2).

**Figure 2.**
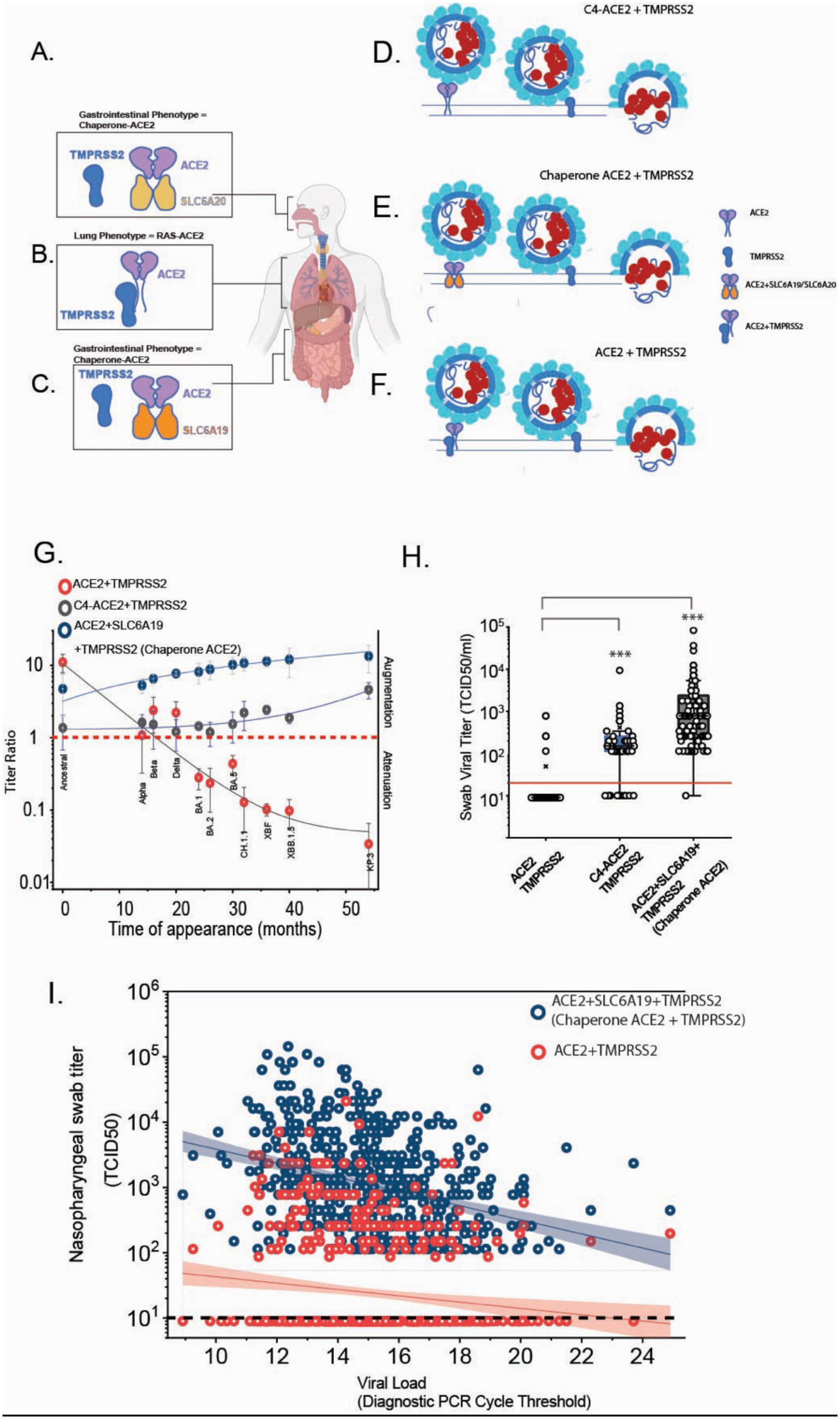
Optimization of live virus assay in response to variant evolution during the Omicron Era. A.-C. -Schematic model of requirements for SARS-CoV-2 cell entry across common viral tissue infection sites. **A**. In nasal epithelium, ACE2 forms a heterodimer of dimers with the solute carrier SLC6A20. **B.** In lung tissue, ACE2 shedding occurs as part of the renin angiotensin system (RAS), where TMPRSS2 can then bind ACE2 to negatively regulated ACE2 shedding. **C.** In intestinal enterocytes, ACE2 forms a heterodimer of dimers with the solute carrier SLC6A19. **D.-H.** Engineered cell lines, and the effect on replication of Omicron lineages. **D**. Cell entry in the context of ACE2 mutagenesis (C4-ACE2) that uncouples ACE2 from TMPRSS2 binding. **E**. Cell entry in the context of ACE2 acting as a chaperone for a solute carrier protein (SLC6A19), which also uncouples ACE2 from TMPRSS2 binding. **F.** Cell entry pathway established for pre-Omicron lineages, which utilizes two entry factors: ACE2 & TMPRSS2. **G**. Trajectory of titers for SARS-CoV-2 lineages over time, using three engineered cell lines (D-F). Here titer ratios are established through SARS-CoV2 variant titers in the parental VeroE6-TMPRSS2 cell line versus 3 versions of the same cell line engineered to express human TMPRSS2 alongside either WT ACE2, C4-ACE2 and Chaperone ACE2(ACE2+SLC6A19). Points and standard deviations represent mean values and variation in titer estimates across three independent experiments. **H.** Validation of the three engineered cell lines (D-F) with primary swabs. Here ACE2+TMPRSS2, C4-ACE2+TMPRSS2 and ACE2+SLC6A19+TMPRSS2 are tested with swabs derived in late 2025 when JN.1 sub-lineages were circulating. Here Tissue Culture Infection Doses (TCID50) are calculated through serial dilution of each isolate across each cell line. Below the red line indicates no titer detected. *** P<0.0001 Mann-Whitney. **I.** In 2025, all swab titers were estimated across two cell lines; ACE2+TMPRSS2 (red circles) and ACE2+SLC6A19+TMPRSS2 (blue circles). Titers using Chaperone ACE2 + TMPRSS2 cell line was consistently detected and 1-2 log10 higher than titers for ACE2 + TMPRSS2 cell line. Each point is a single titer estimate, and values below the dashed line represent undetectable titers. Linear regressions are established using Viral titer (TCID50/ml-Y-Axis) to Viral load (Diagnostic PCR cycle threshold), with shaded areas representing 95% CIs. Data represents titration of 577 individual swabs across the VeroE6-ACE2-TMPRSS2 and TASL-19 cell line over the period of March 2025 to March 2026.

Novel cell lines were engineered to improve *in vitro* replication of Omicron variants (**Figure 2D-F**). The first cell line expressed a known ACE2 mutant (C4-ACE2) which lacks 6 Arginine residues and disrupts TMPRSS2 interactions with ACE2 (**Figure 2D**) ^27^. The second cell line then co-expressed the chaperone ACE2 complex (ACE2 with SLC6A19 at equimolar quantities) and alongside TMPRSS2 (**Figure 2E**). The third cell line expressed RAS-ACE2 (ACE2 and TMPRSS2) (**Figure 2F**). Following the development of this cell line panel, we utilized representative variants spanning years 2020 to 2026 to validate each cell line. In this setting, chaperone ACE2 cell lines sustained replication across all major SARS-CoV-2 variants (Figure 2G). RAS-ACE2 and TMPRSS2 performed poorly over time and progressively attenuated Omicron lineage growth. Whilst the C4-ACE2 mutant cell line also sustained replication across all major variants, replication was significantly less efficient relative to the Chaperone ACE2 + TMPRSS2 line (**Figure 2G&H**).

After development of the three cell lines noted above, incorporating ACE2 related solute carrier proteins, the lines were cross-validated for virus isolation. This included RAS-ACE2+TMPRSS2, C4-ACE2+TMPRSS2, and the Chaperone ACE2+TMPRSS2 line (ACE2+SLC6A19+TMPRSS2) (Fig. 2H). Whilst 28% of nasopharyngeal swabs generated positive growth in the RAS-ACE2+TMPRSS2 line, this increased to 75% across in the chaperone ACE2+TMPRSS2 lines (*n =* 1812 swabs). Furthermore, titers obtained with the Chaperone ACE2 cell line were significantly higher than that observed in the ACE2+TMPRSS2 and C4-ACE2+TMPRSS2 line (Fig. 2I). Given the ACE2+TMPRSS2 cell line was associated with significant growth attenuation for Omicron lineages, we integrated the use of the RAS ACE2 +TMPRSS2 line alongside the Chaperone ACE2 (ACE2+SLC6A19)+TMPRSS2 line for phenotypic surveillance during the OTAC trial. With use of these cell lines, circulating Omicron lineages isolated from 2024-2026 were great than one order of magnitude more permissive in the ACE2+SLC6A19+TMPRSS2 line relative to the commonly used ACE2+TMPRSS2 line (**Figure 2I**).

### Potency and durability of study hIVIG formulations compared to commercial IVIG

To evaluate whether the donor selection approach implemented for manufacturing study hIVIG increased anti-SARS-CoV2 potency and breadth, we compared neutralization testing of hIVIG lots with batches of commercial (non-COVID-19) IVIG units manufactured from plasma donations during similar time frame across six dominant variants that appeared over the 2020-2026 period (**Figure 3A-C**). Each study Vax lot hIVIG used in OTAC had significantly higher titers when compared to standard (non-COVID-19) commercial IVIG formulations manufactured from donors in the same year (**Figure 3D**). All study hIVIG lots manufactured following vaccine campaigns (2021-, 2023-, and 2024-VAX lots) sustained both high titers to the Ancestral as well as sufficient activity against new dominant variants that emerged.

**Figure 3.**
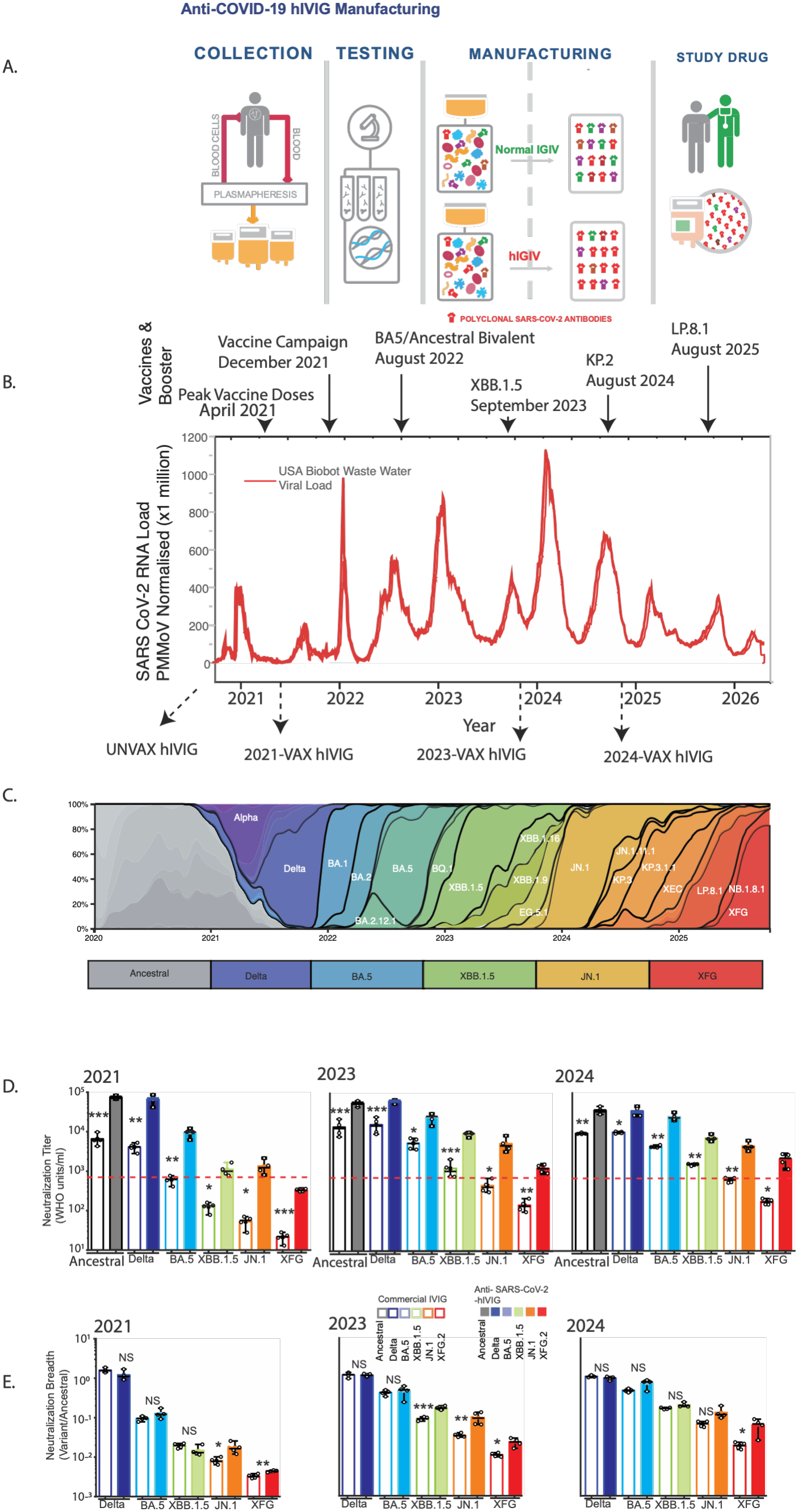
Potency and breadth of Anti-SARS-CoV-2 hIVIG versus commercial IVIG manufactured in the same year. **A.** Manufacturing process for the anti-SARS-CoV-2 hIVIG used in the OTAC trial **B.** Events driving plasma donor immunity over time in the collection country (USA). Plot reflects prevalence of cases estimated by SARS-CoV2 waste-water viral load quantification (https://data.wastewaterscan.org/), normalised to Pepper mild mottle virus (PMMoV), a plant derived RNA virus abundant in human faeces (Kitajima et al, 2018). Arrows above graph indicate the time of release of the ancestral based vaccine, the 3^rd^ dose boosters, and then subsequent variant-targeted vaccine boosters. Dashed arrows below indicate time periods for plasma donor collection for four hIVIG formulations used in the trial (campaigns based in 2020, 2021, 2023 and 2024). **C.** SARS-CoV-2 variants that represent 6 dominant clades that span the course of the trial (Nextstrain). **D &E.** Primary isolates of each were then expanded and tested against commercial IVIG (open histograms) versus anti-SARS-CoV-2 hIVIG formulations (closed histograms). **D.** Titers are presented for commercial IVIG versus anti-SARS-CoV-2 hIVIG relative to the clinical trial threshold (red dashed line). **E.** Neutralization breadth across each variant is calculated based on (Variant Neutralization Titer)/(Ancestral Neutralization Titer). Breadth approaching 1 represents neutralization equivalence to Ancestral. Each point in D&E represents an independent neutralization test per variant, with histograms the mean and error bars the standard deviation of 4 independent neutralization tests. ***p<0.0001, **p<0.001, *p<0.01. T-test & Mann-Whitney (See supplementary tables for p values and statistical tests).

While titers remain several fold higher for study hIVIG lots when compared to commercial IVIG across all major variants (**Figure 3D**), variant breadth calculations (defined as fold loss of titer for a given variant relative to Ancestral) revealed similar to non-significant differences across commercial hIVIG and SARS-CoV-2 specific formulations (**Figure 3E**). Given the observations of changing hIVIG potency and breadth profiles over time (**Figure S2**), this suggests that targeting plasma donations with high anti-Spike immunoglobins can also encapsulate the increasing breadth of neutralization across populations.

### Performance of study hIVIG neutralization capacity against circulating variants

The neutralization titers for study hIVIG formulations are plotted against key variants tested during study in **Figure 4A-D**, with shaded variants reflecting biobank isolates that also matched to participant samples. Protocol V3.0 specified a neutralization capacity threshold (>200 DU; indicated by red-dashed line in Figure 4 plots), below which hIVIG formulations would be removed from study. The 2020-UNVAX lots fell below the 200 DU threshold with Omicron lineages and were pulled from study in December 2022, when protocol V3.0 was developed. The 2021-VAX lots were pulled from the study in November 2024 when neutralization capacity estimates fell below 200 DU for sub-lineages of JN.1 (e.g., KP.2). In practice, the spread of emerging variants was so fast globally that when hIVIG lots were pulled from study, the corresponding lots were pulled from all clinical sites in the network at once. The 2023-VAX and 2024-VAX lots maintained neutralization capacity estimates above protocol V3.0 thresholds through study completion (May 2026).

**Figure 4.**
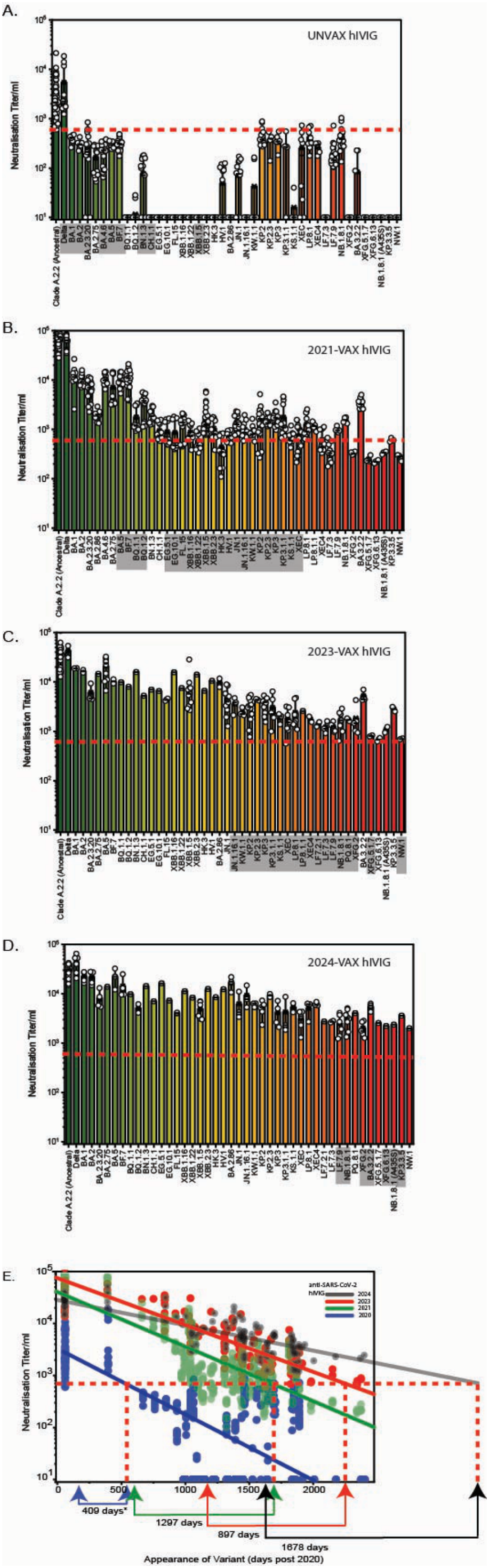
Neutralization titers for patient matched SARS-CoV-2 variants over the course of the trial. Using the expanded SARS-CoV-2 biobank and selection strategy outlined in Fig. 3. Neutralization activities are shown across 46 distinct variants that represented the best match to the participant variant detected in study. The hIVIG formulations used during the trial were **A.** 2020-UNVAX hIVIG **B.** 2021-VAX hIVIG **C.** 2023-VAX hIVIG and **D.** 2024-VAX hIVIG, and all four formulations were tested on all variants for comparison. Variants in shaded on the X-axis appeared in participants treated with the given hIVIG formulation during the trial. Dashed red line represents the clinical trial target potency threshold**. E.** Aggregate data for all variants tested in study (*n*=46 variants). Here neutralization titers to formulations (Y-axis) are plotted against the date of appearance (by GISAID genomic reporting) for each variant tested (X-Axis time in days since the start of 2020). Arrows colored to each formulation establish the time range that each formulation is above the assigned clinical threshold (200 DU, after IC50 normalized to WHO standards): Left arrow is the hIVIG manufacture date and right arrow is the estimated date based on the linear regression that the formulation reaches the clinical threshold (red dashed line). This we express as ‘potency life’ in days. Each point is an independent neutralization run assigned to a variant based on its time of appearance on the X-Axis. Of note, potency-life estimates for 2023-VAX and 2024-VAX hIVIG are derived by linear extrapolation of the variant evasion slope to the clinical threshold, and extend beyond the variants observed during the trial. These estimates assume a constant rate of antigenic evasion and would shorten with the emergence of more evasive lineages. Slope summery for each batch are: For *2020-UNVAX lots = −7.97 × 10⁻⁴ ± 3.34 × 10⁻⁴;2021-VAX = −1.04 × 10⁻³ ± 3.18 × 10⁻⁴; 2023-VAX = −7.24 × 10⁻⁴ ± 1.09 × 10⁻⁴; 2024-VAX = −4.81 × 10⁻⁴ ± 1.02 × 10⁻⁴). Covariance models for differences in slope show significant differences for: 2024 vs 2021, p=< 0.001; 2024 vs 2023, p=0.07; 2021 vs 2023, p=0.003. Comparisons to 2020-UNVAX lots are excluded due to lack of detectable activity across many XBB.1 derived variants. *Linear fits for 2020-UNVAX lots represent estimates for earlier variants, given the re-appearance of neutralisation activity following the appearance of BA.2.86 seveal years later.

### Performance of study hIVIG neutralization capacity against participant-specific variants

After central testing identified individual variants infecting individual participants, variant neutralization estimates from biobank isolates were used to provide hIVIG potency specific to each participant. The proportion of participants administered hIVIG doses that exceeded the 200 DU neutralization capacity threshold was 84% during protocol V3.0, but only 14% under V1.0 or V2.0 (see **Table 1**). Within protocol V3.0, the proportion of participants administered an hIVIG dose >200 DU was high for all formulations, including 91% for 2021-VAX lots (until these lots were pulled for low potency in November 2024) and 85% for 2023-VAX lots (final 2024-VAX lot estimates still pending based on patient WGS data). In summary, the application of a neutralization threshold in protocol V3.0 resulted in a higher and more consistent variant-specific potency for hIVIG doses administered, even as new variants emerged during the trial.

### The durability and breadth of study hIVIG as new variants emerged over time

The potency of the post vaccine study hIVIG lots (i.e., 2021- 2023- and 2024-VAX lots) demonstrated robust durability against participant variants (Figure 4 A-D). The more contemporary 2023-VAX and 2024-VAX formulations had significantly lower titers to Ancestral (**Clade A.2.2; Figure S4**) compared to 2021-VAX, but sustained significantly greater titers to newly emerging variants (**Figure S4; Omicron generations 2022, 2023 and 2024-2026**). Whilst 2021-VAX covered potential immune escape from early 2022 Omicron lineages well, the potency dropped significantly upon the arrival of divergent BA.2.75 derived sub-lineages (**Figure 4B. & Figure S4**). Both 2023-VAX and 2024-VAX lots (**Figure 4 C&D; Figure S4**) demonstrated early equipotency to Omicron lineages appearing from 2022 to 2024 (including early BA.2 Omicron through the more immune evasive BA.2.75 and XBB.1 sub-lineages). This is consistent with 2023-VAX formulations targeting donors who received XBB.1.5 variant-specific boosters. Further, 2024-VAX formulations had greater overall durability due to donors having greater cumulative variant exposure and received updated vaccine boosters (KP.2, a JN.1 sub-lineage). Notably, the trend for increased breadth of 2024-VAX, compared to 2023-VAX, formulations was revealed by the highly divergent JN.1 sub-lineages circulating from 2024 to 2026, particularly the dominant XFG sub-lineage (**Figure 4C&D**).

Tracking variant evasion over time revealed step-wise decreases in neutralization titers at differing rates across hIVIG formulations (**Figure 4E).** When consider variant immune evasion as reflected by the rate of titer loss (i.e., slope of log-titer decline by time since plasma donation; Figure 4E), there is a flattening of the variant evasion slope for 2024-VAX lots compared to earlier formulations. For 2020-UNVAX lots the negative slope of titer decline is potentially underestimated, as apparent by noting the dramatic fall in potency for XBB sub-lineages that then increased for late Omicron JN.1 sub-lineages (Figure 4A). This neutralization pattern for 2020-UNVAX lots across variants likely reflects the re-emergence of neutralization epitope in JN.1 sub-lineages that was shared with Ancestral clades.

Finally, when considering the rate of titer loss (Figure 4E), we then estimated the ‘potency-life’ of each hIVIG formulation defined as the duration that potency remained above the protocol V3.0 neutralization capacity threshold as new variants emerged (arrows below x-axis, Figure 4E). The potency-life of 2020-UNVAX formulations was 0.82 years, and was shaped primarily by low Ancestral neutralization titers, followed by significant titer losses against emerging variants (p<0.0001, Ancestral vs early Omicron lineages; Figure S4). In contrast, the 2021-VAX formulations had an extended potency-life at 3.5 years, primary driven by the highest titers to Ancestral (**Figure 4A–E; Figure S4; p<0.0001**); although their subsequent rate of titer decline against emerging variants was the steepest of the VAX lots. Potency-life estimates for 2023-VAX and 2024-VAX formulations were 2.5 and 4.6 years, respectively. Both estimates extrapolate beyond the variants observed during the trial (May 2026) and assume evasion continues to accumulate at a similar rate, and so may be over-estimates (Figure 4E). Although both 2023- and 2024-VAX formulations had significantly lower titers to Ancestral when compared to 2021-VAX (**Figure S4; p<0.0001**), their greater breadth led to more durable potency against evasive JN.1 sub-lineages and, in the case of 2024-VAX lots, the highly divergent BA.3.2.2 lineage.

## DISCUSSION

The COVID-19 pandemic required innovation and collaboration to address challenges for conducting clinical trials of antiviral therapies. Furthermore, the COVID-19 pandemic also highlighted the power of next generation sequencing technologies that enabled rapid tracking and detection of newly appearing variants within the global community. Here, we present a framework that was developed for the OTAC clinical trial to evaluate anti-SARS-CoV2 hIVIG from 2021 to 2026. The protocol had to be modified in response to viral evolution, and successful aspects of the final version (V3.0) included: a) adaptive design features to maintain and monitor hIVIG potency as new variants emerged, b) pragmatic genotypic and phenotypic viral surveillance that supported real-time neutralization testing of emerging variants, c) adapting neutralization testing methods in response to viral evolution d) estimating variant-specific hIVIG potency during viral evolution. A review of these features follows to inform future trials against similarly evolving pathogens.

### Adaptive protocol design features to maintain hIVIG potency

A central challenge for OTAC was that study hIVIG neutralization activity inevitably erodes over time for an evolving novel pathogen. The traditional approach of issuing new protocol versions when new/updated investigational product entered the trial (i.e., moving from UNVAX to VAX-hIVIG formulations) was problematic in at least two ways. First, between 2021 and 2023, the study was paused twice while protocol updates were reviewed through ethics and regulatory agencies globally. For example, under protocol V1.0 and 2.0, nearly half of the time <50% of sites were open to enrolment; in contrast, the entire time V3.0 was active ≥50% of the network sites were open to enrolment. Second, manufacturing new hIVIG formulation only after variants emerged delays their entry into the trial. Protocol V3.0 studied multiple hIVIG formulations using pre-specified criteria and planned new manufacturing campaigns in advance of new variants emerging. These adaptive features improved trial performance with enrolment rates increasing from 10 to 14 per month under V3.0 (compared to prior version), despite concurrent declines over time in COVID-19 case rates after the release of V3.0 (March 2023).

Ultimately, protocol V3.0 utilized hIVIG lots from three different donor campaigns (in 2021, 2023, and 2024). Although it was not known what level of neutralization would be required for clinical benefit, establishing targets was essential to develop guidance in V3.0 regarding the use/removal of individual hIVIG formulations without stopping enrolment. Protocol V3.0 leveraged real-time neutralization testing of hIVIG against community isolates (below), which then facilitated the implementation of a pre-specified neutralization capacity threshold that was applied to all study hIVIG lots and also linked to the predominant variant(s) circulating at the time. Prior to implementing this design feature, approximately 80% of participants received hIVIG dose that was below the neutralization capacity threshold for the variant they were infected with (participant variants identified by WGS after enrollment). Whereas, under protocol V3.0, >84% of participants received an hIVIG dose above the pre-specified neutralization target. Future trials of antibody based therapy should consider implementation of variant specific neutralization targets combined with plans to update hIVIG formulations regularly (regardless of pace of viral evolution). Further, hIVIG strategies could prioritize plasma units with increased breadth as evidenced by higher titers to contemporary circulating variants (versus ancestral lineage).

### Genotypic and phenotypic viral surveillance to support real-time neutralization testing

Two key resources central to the success of OTAC V3.0 were a viral isolate biobank with high coverage of circulating variants and access to global genomic datasets to inform clinical trial decisions in real-time. At the center of this approach was the use of primary clinical isolates, which was important for several reasons. First, procurement of viral isolates from a surveillance biobank was efficient and expedient. Informed by models of lineage dynamics, emerging variants were identified that were rising (or predicted to rise) in prevalence. This facilitated faster turnaround times for obtaining, expanding, and testing live primary isolates, when compared to reverse engineered assays (eg. construction of spike glycoproteins for pseudotyping assays). Secondly, many regulatory bodies approving clinical therapies prioritize the use of clinical isolates for *in vitro* testing. Finally, the use of primary isolates encapsulates the potential role of all viral proteins in not only driving viral replication and tropism but also the ability of the whole virus to be neutralized not only during cell entry but also in a spreading viral culture.

As the COVID-19 pandemic evolved, the approach for biobanking viral isolates also adapted. Early in the pandemic, clinical viral isolates were obtained by partnering with quarantine testing strategies and then later pivoted to large diagnostic pathology providers when community spread and variant diversification was high. Whilst isolation and expansion of variants was sustained and focused towards the NSW state in Australia, the combination of quarantine testing and sustained testing within community samples was sufficient to capture broad variant coverage reflecting global circulation. On this foundation, the OTAC team could procure biobanked isolates after a key variant was identified as rising in circulation and then proceed with real-time neutralization testing. Given the dominance of whole viral genome testing during the COVID-19 pandemic, an expanded network of laboratories for similar genotype to phenotype surveillance could enable increased scales of testing that provide additional contingencies if and when laboratory activities were disrupted. Ultimately, without biobank isolates, procurement of variants for neutralization testing of study hIVIG would be delayed by weeks to months

Finally, without the development of variant growth algorithms, variants would not be identified for neutralization testing until after they had come to dominate infections. The growth projections were used to inform and prioritize which variants to procure from the biobank, using methods that leveraged many pragmatic and open source websites (e.g. Nextstrain, Outbreak.info, CoV-Spectrum) that distilled global genomics datasets (e.g., GISAID). The combined global sequencing efforts contributed to a highly collaborative and effective means to identify variants of concern in advance of their becoming dominant globally. Open sharing of sequence data was also important for public health responses during the trial, as freely available genome datasets were analyzed through informal but highly dynamic variant tracking that led to identification of key variants of interest (VOI) well in advance of WHO designations.^28,29^ In several instances the Pango designation processes identified lineages that prompted isolate procurement and neutralization testing for this trial in advance of formal variant designation.

### Adapting neutralization testing to changes in viral tropism

Over time we observed viral tropism evolution, characterized by apparent SARS-CoV2 adaptations to receptor conformations. For instance, Omicron lineages became highly dependent on ACE2 conformations that were restricted from binding to TMPRSS2. Physiologically ACE2 is quarantined from TMPRSS2 through complexing with tissue restricted solute carriers (such as SLC6A19, abundant within the intestine and SLC6A20 in the respiratory tract). The formation of the ACE2-Solute carrier complex (defined as Chaperone ACE2) enables the use of TMPRSS2 by Omicron lineages. Without the presence of solute carriers alongside ACE2, Omicron lineages are unable to efficiently utilize TMPRSS2^22,23^. Over time, the dependence on chaperone ACE2 and TMPRSS2 for Omicron lineages consolidated and peaked during the XBB.1 and JN.1 Omicron era. Omicron isolate replication was then increasingly refractory within cells expressing ACE2 and TMPRSS2 alone (i.e. without ACE2 related solute carriers).

As a result of these changes in viral tropism, the ability to isolate primary isolates from clinical surveillance biobank decreased significantly. Furthermore, the ability to expand, titer and work with primary isolates during neutralization testing of Omicron isolates was not feasible. With the knowledge ACE2-TMPRSS2 dynamics were negatively gating TMPRSS2-use by Omicron lineages, the study team engineered clonal cell lines that either incorporated ACE2 mutants (C4-ACE2) or co-expressed relevant solute carrier proteins, enabling restoration of TMPRSS2 use by viral isolates. Importantly, this strategy of engineering cell lines not only increased primary isolate capture but facilitated more rapid Omicron expansions and enabled alternative methods to determine neutralization responses. During the OTAC trial, assays were optimized to rapidly isolate (three-day culture) and expand (24-hour culture) viral isolates, enabling results overnight (20 hours) and generation of neutralization data on key variants within one week of swab receipt ^19^. Without adapting cell culture methods, neutralization testing would have been delayed or not feasible at all to support real-time decisions regarding hIVIG potency under protocol V3.0.

### Estimating variant-specific hIVIG potency

Standardizing and evaluating hIVIG treatment potency was particularly challenging with an evolving viral pathogen. Protocol V3.0 addressed this challenge by estimating neutralization capacity of each hIVIG lot for any biobank isolate projected to become a dominant variant. Estimating variant-specific hIVIG potency in real-time was a novel feature that facilitated the inclusion of pre-specified variant neutralization targets in protocol V3.0. These design features both improve rigor and consistency with respect to hIVIG potency during the trial

These methods were further refined by linking hIVIG neutralization estimates for biobank viral isolates to each of the individual variants sequenced from trial participants. The generation of these participant-specific potency estimates can then be used to evaluate ‘dose effects’; e.g., subgroup analyses evaluating whether clinical efficacy varies by the hIVIG potency delivered to a given participant (outlined in Protocol V3.0). In summary, estimating variant- and participant-specific hIVIG potency is highly novel, and should be incorporated into future clinical trials of antibody-based therapies. This is especially relevant with the exponential expansion and use of whole genome pathogen sequencing for decisions both in public health and in clinical trials.

Ultimately, protocol V3.0 effectively leveraged hIVIG formulations that effectively increased potency and durability as the trial progressed. When compared to monoclonal antibody therapies,^5,19,30,31^ anti-SARS-CoV-2 hIVIG demonstrates substantially greater durability against spike protein polymorphisms by incorporating increasing breadth as a consequence of maturing immunity over time in the donor population. Whilst “off the shelf” non-SARS-CoV-2 commercial IVIG formulations sustain similar breadth and durability over time, the neutralization titers were orders of magnitude higher for OTAC study hIVIG formulations. Specifically, following global vaccine campaigns, including variant-specific boosters, population immunity increased not only in neutralization titers but also significantly in breadth over time.^1,20^ The first OTAC hIVIG formulation utilizing vaccinated donors (2021-VAX lots) sustained very high titers to Ancestral, Delta and early Omicron variants, many fold higher than what single units of convalescent plasma would achieve, but potency then decreased for later Omicron variants. Successive hIVIG formulations (2023- and 2024-VAX lots) demonstrated a small but step-wise reversal of the initial Ancestral imprinting phenotype and importantly demonstrated increasing titers and breadth across all contemporary Omicron variants tested (through early 2026).

### Limitations

The approach developed for protocol V3.0 has limitations. The use of multiple hIVIG lots manufactured in different years inserts heterogeneity into the intervention that may make clinical interpretation challenging. However, we developed variant specific neutralization targets to help mitigate potency variability, and this model of updating hIVIG over time mimics the real-world application of any hIVIG that demonstrated clinical benefit. Importantly, this approach also cannot assure a minimum potency for each participant enrolled, given that variant specific potency for hIVIG lots utilized the surveillance biobank to provide estimates in real-time. That is, sequencing of variants infecting participants occurred from stored specimens and performing this work closer to real-time would have further improved potency monitoring during the trial. Finally, there is a substantial financial cost required to support multiple hIVIG manufacturing runs, global distribution of study drug during the trial, and maintaining and adapting laboratory methods to support neutralization testing during the trial.

## Conclusion

The OTAC trial methodologic framework provides a ‘roadmap’ for future trials studying passive immune therapy for novel and evolving pathogens. Keys to the success were the use of an adaptive protocol design utilizing multiple hIVIG formulations manufactured to commercial safety standards, biobanking clinical viral isolates for real-time neutralization testing, adapting laboratory assays to viral evolution, and the ability to monitor and estimate variant-specific potency. This adaptive approach informed by real-time pathogen testing should be leveraged in the design of clinical trials testing prevention and/or treatment strategies during future pandemics.

## Supporting information

Raw datasets

## Data Availability

All data produced in the present work are contained in the manuscript or in listed online repositories. The raw sequencing data used in this study have been deposited into NCBI SRA in a BioProject: PRJNA1522908

## Availability of data and materials

The raw sequencing data used in this study have been deposited into NCBI SRA in a BioProject: PRJNA1522908

## Supplemental Methods

### hIVIG formulations

Study hIVIG was manufactured by Grifols, in accordance with standardized procedures and clinical safety standards used for manufacturing commercial IVIG. In brief all units met the U.S. federal requirements for source plasma, were screened for common blood-borne viruses, and were tested for anti-SARS-CoV2 IgG levels ^15,16,18^. Plasma units selected for hIVIG manufacturing were pooled and subjected to alcohol fractionation and caprylate/chromatography purification, resulting in highly purified IgG solutions formulated at 10% (w/v) protein with glycine at a low pH. Each formulation represented the accumulation of population immunity at the point primarily from US plasma donations (Fig. S1B). The first formulations were derived from primarily convalescent immunity. The second following the peak vaccination in the US and the start of the BA.1 Omicron wave. The third was in late 2023 following the peak XBB.1.5 case wave and the release of the XBB.1.5 updated mRNA vaccine. The fourth and last formulation in late 2024 followed resolution of the JN.1 case wave and the release of the KP.2 updated mRNA vaccine (JN.1 sub-lineage). For Protocol V.1.0 Every donor unit exceeded the upper range of the VITROS Anti-SARS-CoV-2 IgG assay, and 26 lots were manufactured under this campaign, designated 2020-UNVAX hIVIG. For Protocol V2.0 units were selected first by exceeding the VITROS upper range, and then, among those units, by pre-diluted VITROS or Abbott Architect testing — assays with a higher dynamic range — to identify a very high titer subset.

### Commercial IVIG

For commercial IVIG formulations that underwent neutralization testing but were not used within the trial, donations were also collected by plasmapheresis in U.S. centers and within a similar timeframe as study hIVIG. For plasma units used in commercial IVIG, donors were not restricted to those following vaccination or recovery from COVID-19, and plasma units were not screened for high anti-SARS-CoV2 IgG titers. With the exception of not testing for anti-SARS-CoV2 IgG levels, manufacture proceeded in accordance with trial formulations.

### Study hIVIG distribution and blinding

PCI Pharma Services oversaw distribution of study hIVIG to clinical sites in twelve countries, supplied from one of two central depots in the U.S. and European Union (Ireland), with some sites using additional regional depots (Mexico, Argentina, Singapore). Allocation of hIVIG doses were prioritized for sites with higher enrolment rates. In addition, timelines for importation into countries need to be considered to prevent gaps in hIVIG access at sites that would cause a pause in enrolment.

Site staff were blinded to treatment allocation (active hIVIG versus placebo), aside from a site pharmacist. Given that IVIG and saline (placebo) can be distinguished by color, a non-transparent sleeve was placed over study treatment infusion bags. hIVIG formulations that were pulled from study due to low variant potency (see below) were quarantined, so enrolment utilized only high potency lots.

### Variant sequencing for OTAC participants baseline specimens and the clinical isolate biobank curated for neutralization testing

Whole genome sequencing was divided into two separate activities. The first for OTAC participants which determined the variant each participant acquired during the trial. The second was based on the surveillance activities in Fig.3 that links viral genomes to the real-time clinical isolate biobank.

#### i. Variant sequencing for baseline specimens from OTAC participants

mid-turbinate nasopharyngeal swabs were collected at enrolment and cryopreserved until whole genome sequencing (WGS) was performed centrally. Mid-turbinate nasopharyngeal swabs were collected from participants at enrollment and stored at −80C until processing. Sampling of mid-turbinate nasal swabs was performed similarly across trials. SARS-CoV-2 viral RNA was extracted from mid-turbinate nasal swabs using the EZ1 kit (Qiagen, Germantown, MD) or ExiPrep 96 Viral kit (Bioneer, Inc., Oakland, CA) and reverse transcribed using LunaScript RT SuperMix (New England Biolabs, Ipswich, MA). cDNA was amplified in two pools of overlapping amplicons using primer mixes 1 and 2 of the VarSkip v2b SARS-CoV-2 RT-PCR Module (New England Biolabs). The two amplicon pools were combined and sequenced using an Illumina MiSeq at the NIH Intramural Sequencing Center (NISC). Sequence reads were analyzed using a modified version of the StaPH-B Cecret pipeline,^32^ configured for the VarSkip v2b amplicon scheme and majority consensus sequence generation. Briefly, reads underwent adapter and quality trimming with SeqyClean ^33^, were aligned to the SARS-CoV-2 Wuhan-Hu-1 reference genome (GenBank MN908947.3) using BWA-MEM ^34^, and amplicon primers were trimmed using iVar ^35^ with the VarSkip v2b primer scheme. Majority consensus sequences were generated with iVar from mpileup files produced using SAMtools^36^, using a minimum read depth of 10 and a minimum base quality score of 30; positions not meeting these criteria were represented as N. Pango lineages were assigned from consensus sequences using Pangolin^37^; during project-level summarization, previously sequenced samples were reassigned using the current Pangolin version to maintain consistent lineage assignments across the dataset.

#### ii. Procurement, biobanking and sequencing of primary viral isolates via community surveillance

Viral swabs were obtained by two methods. During 2020-2022, remnant positive swabs were obtained from consolidated New South Wales (NSW) quarantine testing of returning international travellers ^19^. From 2023-2026, when SARS-CoV-2 was widespread in the community, we partnered with a diagnostic pathology provider (Douglass Hanly Moir Pathology [DHM]) to obtain remnant positive patient swabs from a network of >500 collection testing sites. SARS-CoV-2 positive swabs were selected by a diagnostic PCR cycle threshold less than 20, and sampling was randomised across the network to decrease the potential for isolating a singular variant cluster. Remnant swabs were then deidentified and cryopreserved at −80^0^C (24-48 hours after collection). Cryopreserved swabs were banked (25 per week). Cryopreserved swabs from the study biobank were processed as follows: Approximately 200ul of thawed sample was filtered through a 0.5ml sterile 0.22 µm centrifugal column (Sigma, UFC30GV25) at 10,000 xg for 10 minutes at 4^0^C. Sterilised samples were serially diluted using a 1:3 dilution series (100 µL sample to 200 µL MEM-2%FBS [M2] media). 20 µL was then transferred to 4 wells of either TASL-19 cells (5 x 10^3^/well in 384-well plates) or VeroE6-ACE2-TMPRSS2 (cell line details as previously described^23,24^). Titers were scored across both cells lines through visual inspection of cytopathic effects and then 50% tissue culture infectious dose (TCID50) calculations through the Spearman-Karber method ^38^. Following titer calculations, supernatant (40ul to 120µL; passage 1) from infected wells (positive for cytopathic effects via light microscopy) was transferred to 1.0 x10^6^ TASL-19 cells in 0.5mls of MEM-2%FBS (M2) and incubated for 30 minutes at 37^0^C in a sterile 1.5mL conical tube. This culture was transferred to 2mLs of M2 media in a 6-well plate) and incubated under standard conditions (37°C, 5% CO_2_) until noticeable cytopathic effects were observed (large syncytia and lifting of 50% of the cell sheet; typically within 24-72 hours in the TASL-19 line). This supernatant (passage 2) was collected and cleared via centrifugation at 1200xg for 10 minutes, frozen at −80°C then thawed to determine median 50% tissue culture infectious dose (TCID_50_/mL) in TASL-19, according to the Spearman-Karber method. Throughout, 0.5mls passage 2 stocks were heat inactivated at 60^0^C to be removed from PC3 containment and then subjected to whole genome sequencing (WGS) as previously described ^39^. All isolate sequences from passage 2 were deposited to GISAID and included in NSW genomic surveillance (https://www.health.nsw.gov.au/Infectious/covid-19/Pages/reports.aspx).

### Cell culture

A cell line highly permissive for SARS-CoV-2 replication (HAT-24) was identified through lentiviral transduction of Hek293T (Thermo Fisher Scientific, #R70007) clonal selection and used for neutralization assays as previously described.^19,24^ This assay has been extensively cross-validated with the VeroE6 cell line^19^ and for the OTAC trial it was cross-validated with the neutralization assay platforms used in a prior COVID-19 trial ^40^. VeroE6-TMPRSS2 (Vero-T) cells were kindly provided by Professor Alex Khromykh (University of Queensland) and represent the VeroE6 cell line (ATCC® CRL-1586™) with lentiviral transduction of the TMPRSS2 gene as previously described ^41^. During the trial, this latter cell line was further transduced with the C4-ACE2 mutant and ACE2+SLC6A19 as previously described ^1,22,23^. The TASL-19 line is available at the BEI repository under Cat#NR-61124. All cells were cultured in Dulbecco’s Modified Eagle Medium (Gibco, 11995073) containing 10% heat inactivated foetal bovine serum (Gibco, 10099141; DMEM-10%FBS) at 37°C, 5% CO2 and >90% relative humidity. For the VeroE6 cell lines, authentication was performed as previously described^1,22,23^. All engineered cell lines used herein were single cell sorted with a single clone used throughout. Transduction of all factors were verified by flow cytometry and/or western blotting as previously described^1,22,23^. The introduction of the C4-ACE2 equivalent was determined following DNA extraction of clonal cells and sequencing of the ACE2 amplicon following PCR. The Short Tandem DNA Repeat (STR) profiling of HAT-24 has been previously described ^19^.

## Supplemental Tables and Figures

**Supplementary Table I.**
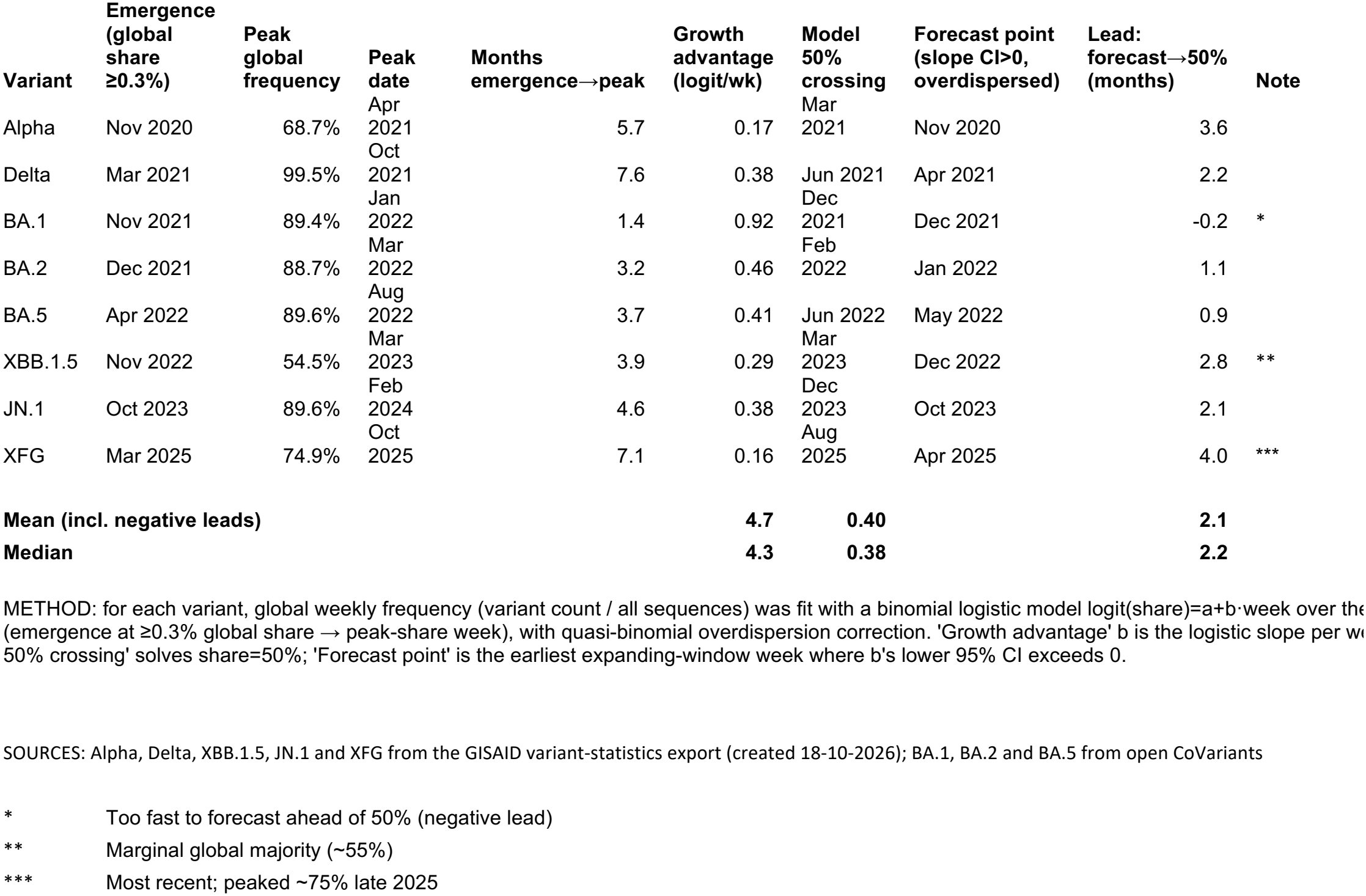
SARS-CoV-2 variants: emergence to peak global frequency. *Fitted from global weekly sequence frequencies (GISAID variant-statistics & CoVariants)*.

| **Variant** | **Emergence (global share ≥0.3%)** | **Peak global frequency** | **Peak date** | **Months emergence→peak** | **Growth advantage (logit/wk)** | **Model 50% crossing** | **Forecast point (slope CI>0, overdispersed)** | **Lead: forecast→50% (months)** | **Note** |
|---|---|---|---|---|---|---|---|---|---|
| Alpha | Nov 2020 | 68.7% | Apr 2021 | 5.7 | 0.17 | Mar 2021 | Nov 2020 | 3.6 |  |
| Delta | Mar 2021 | 99.5% | Oct 2021 | 7.6 | 0.38 | Jun 2021 | Apr 2021 | 2.2 |  |
| BA.1 | Nov 2021 | 89.4% | Jan 2022 | 1.4 | 0.92 | Dec 2021 | Dec 2021 | -0.2 | * |
| BA.2 | Dec 2021 | 88.7% | Mar 2022 | 3.2 | 0.46 | Feb 2022 | Jan 2022 | 1.1 |  |
| BA.5 | Apr 2022 | 89.6% | Aug 2022 | 3.7 | 0.41 | Jun 2022 | May 2022 | 0.9 |  |
| XBB.1.5 | Nov 2022 | 54.5% | Mar 2023 | 3.9 | 0.29 | Mar 2023 | Dec 2022 | 2.8 | ** |
| JN.1 | Oct 2023 | 89.6% | Feb 2024 | 4.6 | 0.38 | Dec 2023 | Oct 2023 | 2.1 |  |
| XFG | Mar 2025 | 74.9% | Oct 2025 | 7.1 | 0.16 | Aug 2025 | Apr 2025 | 4.0 | *** |
| **Mean (incl. negative leads)** |  |  |  |  | **4.7** | **0.40** |  | **2.1** |  |
| **Median** |  |  |  |  | **4.3** | **0.38** |  | **2.2** |  |

METHOD: for each variant, global weekly frequency (variant count / all sequences) was fit with a binomial logistic model logit(share)=a+b·week over the [illegible] (emergence at ≥0.3% global share → peak-share week), with quasi-binomial overdispersion correction. 'Growth advantage' b is the logistic slope per we[illegible] 50% crossing' solves share=50%; 'Forecast point' is the earliest expanding-window week where b's lower 95% CI exceeds 0.
SOURCES: Alpha, Delta, XBB.1.5, JN.1 and XFG from the GISAID variant-statistics export (created 18-10-2026); BA.1, BA.2 and BA.5 from open CoVariants
\* Too fast to forecast ahead of 50% (negative lead)
\*\* Marginal global majority (~55%)
\*\*\* Most recent; peaked ~75% late 2025

**Figure S1:**
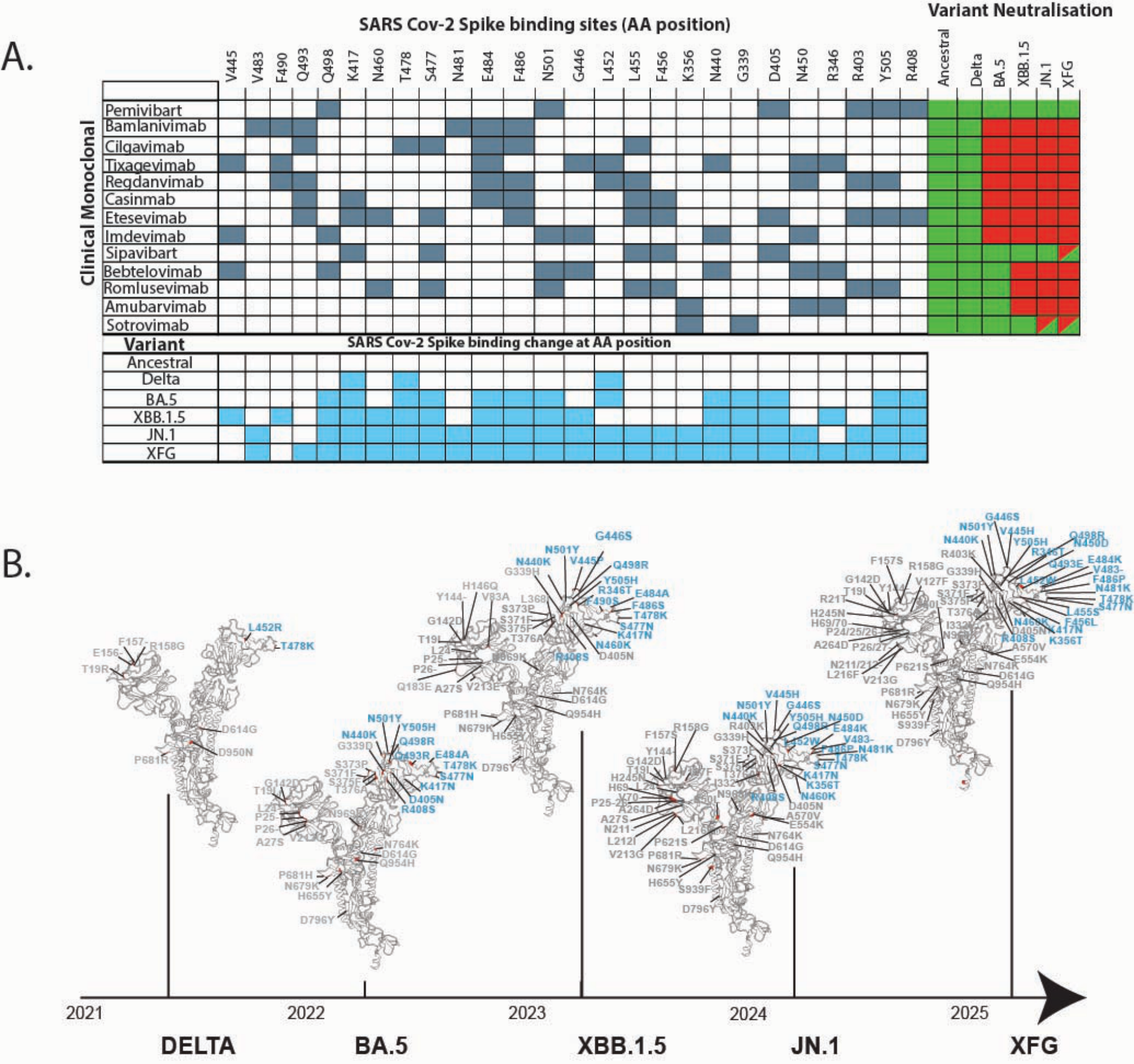
Spike protein polymorphisms and neutralization activity. **A.** Clinically approved monoclonal antibodies and key Spike mutations within signature variants. Amino acid binding sites for each MAb are presented in grey. Below, amino acid change at the MAb binding site are presented in blue for representative variants that appeared across the pandemic: Ancestral, Delta, BA.5, XBB.1.5, JN.1 and XFG. To the right, the MAb neutralization activity (green) and resistance or significant reduced efficacy (red) is highlighted. Significant resistance but with residual neutralization capacity are highlighted as red/green. **B.** Changes in the Spike glycoprotein over time. Accumulative changes are highlighted at amino acid position with the change indicated by the Spike position based on Ancestral amino acid position and the change nomenclature XNNNY, where X is the former amino acid, Y represents the new amino acid and NNN is the amino acid position in Spike. Given viral neutralization is primarily mediated by antibodies binding to the receptor binding domain (RBD), we have highlighted this region with amino acid changes in blue. 5 dominant variants are highlighted here to represent the last 6 years of viral evolution.

**Figure S2.**
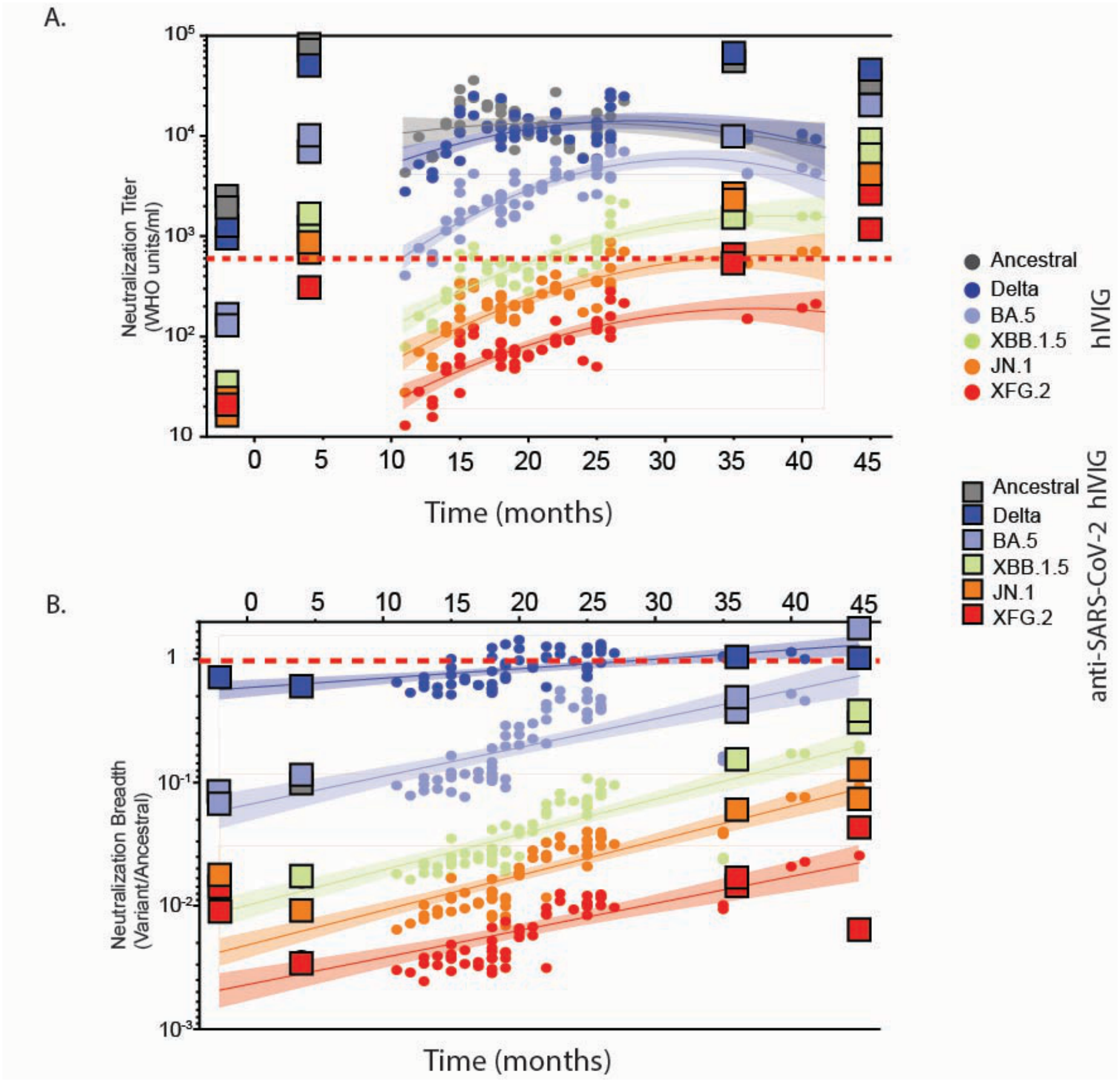
Potency, breadth and durability of study hIVIG against participant specific variants over time. **A.** Clinical IVIGs were sourced based on donations restricted to a singular month (filled circles) for comparisons over time with study anti-SARS-CoV-2 IVIG (filled squares) presented at the time plasma donations were acquired prior to manufacture. Thus, all IVIG titers have been presented based on their plasma donation dates (x-axis). Polynomial curve fits with 95% CI (shaded area) are presented for commercial IVIGs. Potency of study hIVIG lots are consistently higher for each variant over time, with enrichment of plasma donors with high anti-SARS Spike immunoglobulins establishing high titers from the first 2021 VAX hIVIG formulation. Statistical comparisons of SARS-CoV-2 vs commercial IVIG are presented in Fig. 3D. **B.** Commercial IVIG variant breadth trajectories (circles) relative to hIVIG study lots (squares). ‘Variant breadth’ is calculated as titer ratios of Ancestral:Variant. Ratios approaching 1 (red dashed lined) have increasing breadth to Ancestral. Ratios>>1 have low breadth. Shaded lines represent linear curve fits with 95% CI for commercial IVIGs only. Here, breadth appears as a shift downward in the linear regression for each key variant. Over time breadth matures at a similar rate for both hIVIG and commercial IVIG lots across variants. Statistical comparisons of SARS-CoV-2 vs non-SARS-CoV-2 hIVIG breadth is presented in Fig. 3E.

**Figure S3:**
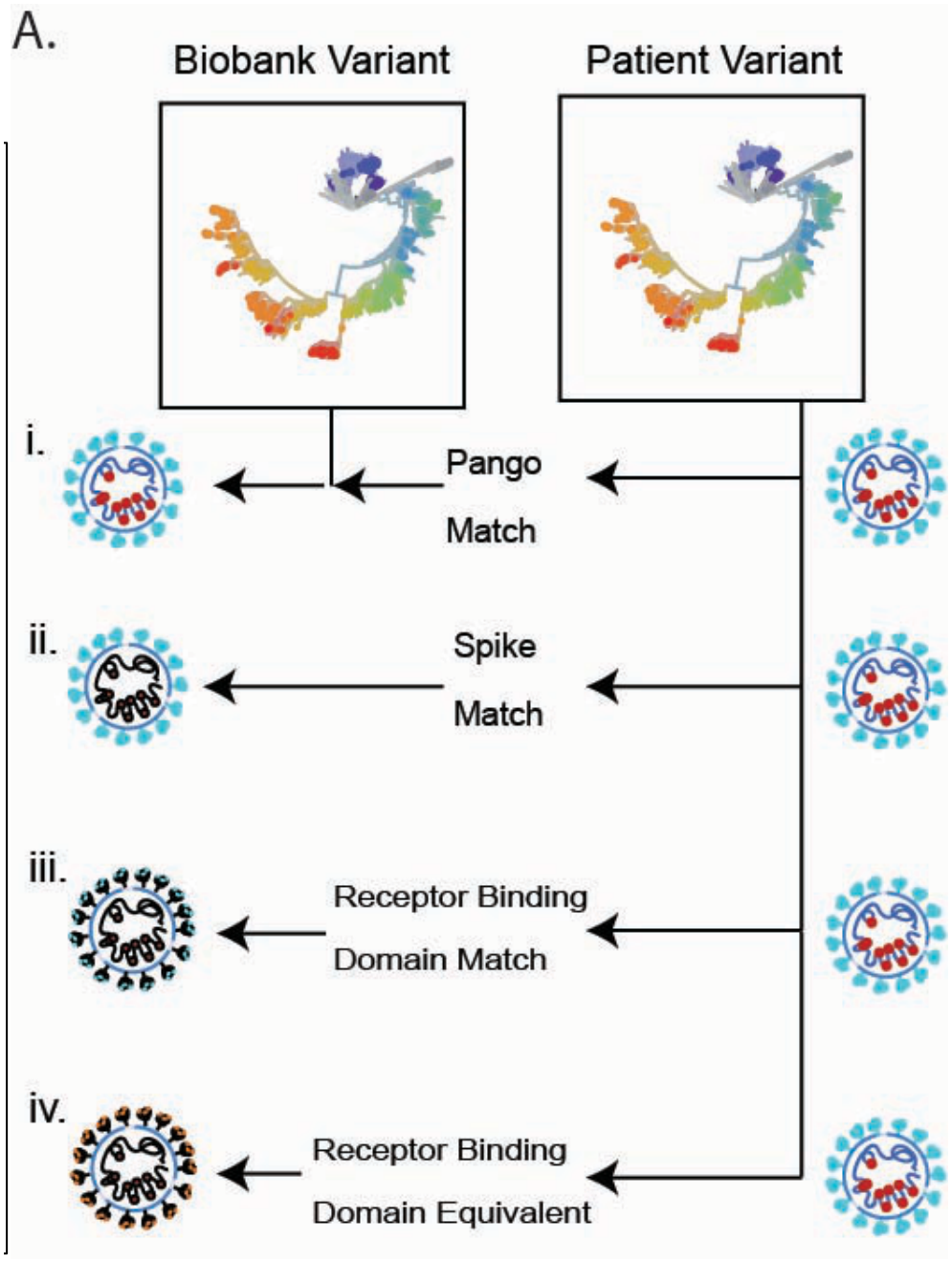
Matching each participant variant to a representative isolate from biobank Strategy for estimating participant-specific potency of study hIVIG lots. Here, SARS-CoV-2 isolates from the study surveillance biobank were utilized as the reference library. Following whole genome sequencing of the participant’s viral genome, the participant variant was linked as a match or equivalent to an isolate in the biobank library by applying the following prioritization: i) Pango lineage with Spike glycoprotein match, ii) Spike glycoprotein match only, iii) Spike Receptor Binding Domain match or iv) Spike Receptor Binding Domain equivalent. For the latter equivalent isolates were determined using the neutralization calculator (https://jbloomlab.org/posts/2024-11-20_escapecalc_update.html), where the RBD changes in the biobank isolate versus the patient isolate are analyzed for potential loss in neutralization. RBD amino acid changes are ignored if the change does not result in >10% drop in neutralization.

**Figure S4.**
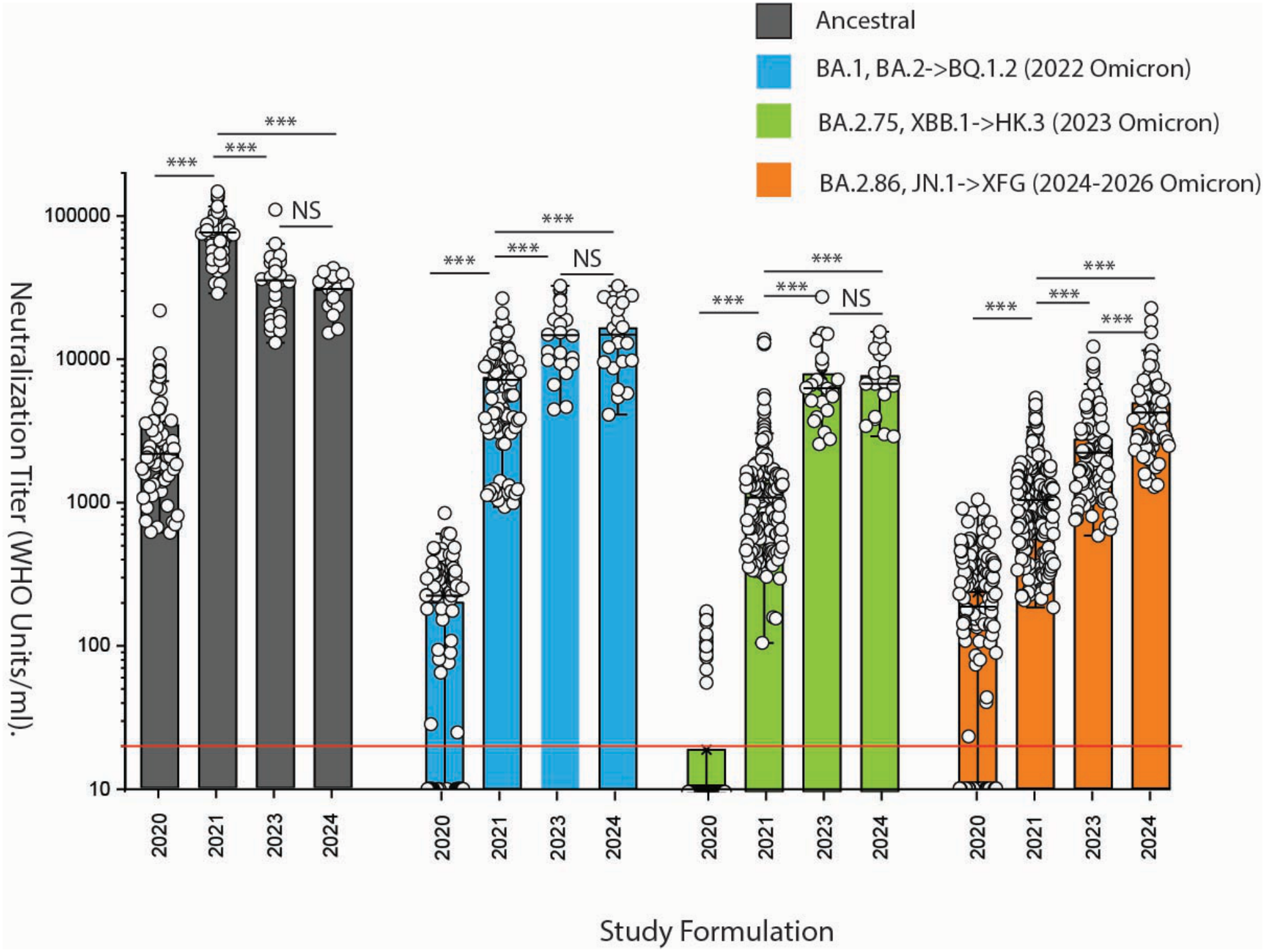
Aggregate titers of study formulations to Ancestral and three generations of Omicron lineages versus Ancestral. From Fig 4. neutralization titers are grouped for initially Ancestral and then early 2022 Omicron lineages (BA.1, BA.2, BA.2.3.20, BA.5, BF.7, BQ.1.1 & BQ.1.2), 2023 Omicron lineages (BA.2.75, BN.1.3, CH.1.1, EG.5.1, EG.10.1, FL.15, XBB.1.16, XBB.1.22, XBB.1.5, XBB.2.3, HK.3 & HV.1) and finally 2024-2026 Omicron lineages (BA.2.86, JN.1, JN.1.16.1, KW.1.1, KP.2, KP.2.3, KP.3, KP.3.1.1, KS.1.1, XEC, LP.8.1, LP.8.1.1, XEC4, LF7.2.1, LF.7.3, LF.7.9, NB.1.8.1, PQ.8.1, XFG.2, XFG.5.1.7, XFG.6.13, NB.1.8.1 (+A435S), KP.3.3.5 & NW.1. BA.3.2.2 is excluded from analysis as there were limited lineages to pool with this variant. *** P<0.0001 & NS = not significant; Mann Whitney; See supplementary tables for outline of full statistical testing).

## Acknowledgements and Funding Statement

The authors have reported the following: S. G. T. reports receiving funding through Leidos subcontract 24X037F. P. V. reports being an employee of Grifols Therapeutics and a manufacturer of the hIVIG Study Drug. T. W. reports being an employee of Grifols Therapeutics. E. M. reports being an employee of Grifols Therapeutics. M. C. W. reports being employed by Douglass Hanly Moir Pathology. R. J. R. reports being supported by National Health and Medical Research Council Investigator Grant (GNT2018222). R. L. D., J. L. H., and P. L. report that this project has been funded in whole or in part with federal funds from the National Cancer Institute, National Institutes of Health, under Contract No. 75N91019D00024. The content of this publication does not necessarily reflect the views or policies of the Department of Health and Human Services, nor does mention of trade names, commercial products, or organizations imply endorsement by the U.S. Government. M. K. J. reports funding from Gilead Sciences, Abbvie, and GlaxoSmithKline with all grant and trial funding paid to her institution. JDG reports a grant from Gilead; contracted research from Gilead, BioVie, Pfizer and Helix, and serving as a consultant or advisory board member for Gilead, Merck and Invivyd, and as a speaker for Gilead, outside the submitted work. G. T. reports having received honorary form Gilead Hellas and grants unrelated to this study and paid to her institution from Gilead Sciences, UCL UK, EU structural funds and National Funds. A. A. P. reports receiving funding from the UK Medical Research Council. L. C. reports funding from Gilead Sciences and MERCK with all trial funding paid to their institution. K. S. S. reports being currently employed by Generate:Biomedicines with all manuscript review work being completed while they were employed by NIAID. A. L. G. reports that their participation in this work was funded entirely by the US National Institutes of Health (NIH), National Institute of Allergy and Infectious Diseases (NIAID), and that the Medical Research Council (MC_UU_00004/05) funded a proportion of their salary during this period. Their institution has received funding from Moderna, Novavax, BioNTech, and other companies to conduct vaccine trials related to respiratory viral infections. A. L. G. attended a Gilead-sponsored meeting in Madrid in 2024 focused on COVID-19 and respiratory viral infections. They are named as an inventor on a patent covering a promoter construct used in ChAdOx1-based vaccines, including ChAdOx1-nCoV-19, and may receive a share of royalty income paid to the University of Oxford from sales of this vaccine by AstraZeneca and its sublicensees under the University’s revenue-sharing policy. A. L. G. also serves as Vice President of the British Infection Association, a UK-based charitable professional organization, and holds shares through investment portfolios, including a pension. J. L. reports receiving funds from the Danish National Research Foundation (award 126). G. V. M. reports grant funding from GSK, advisory board participation for GSK and Pfizer, travel support and speaker fees from Pfizer, and funding through an NHMRC Investigator Grant. A. D. K. reports receiving funding through NHMRC and MRFF. J. D. N. reports receiving funding through NIH NIAID. None declared (A. Aggarwal, M. A., C. D. M., A. M., D. M. V., G. C., J. A. N., L. K. S., S. L. E., E. M., A. N. G., J. K., V. S., B. M., M. R. H., W. C., B. T. S., V. N., A. H., I. B., A. Avihingsanon, W. M., M. C., J. L., R. P., T. O. J., M. H., P. G. F., L. W., E. S. H., W. H. S., S. L. P., A. C. W., C. R., H. C. L., J. V. B.)

## Contributions

S. G. T., M. A., D. M. V., T. W., E. M., G. T., T. O. J., E. S. H., A. L. G., J. L., A. D. K., C. R., J. D. N., H. C. L., and J. V. B. contributed to the study conception and design. S. G. T., A. Aggarwal, M. A., C. D. M., A. M., G. C., M. C. W., E. M., A. N. G., J. K., V. S., R. J. R., M. R. H., R. L. D., V. N., A. H., M. K. J., J. D. G., A. Avihingsanon, W. M., M. C., G. T., A. A. P., J. L., R. P., T. O. J., M. H., L. C., P. G. F., L. W., S. L. P., A. C. W., G. V. M., C. R., and J. D. N. contributed to the acquisition of data. S. G. T., A. Aggarwal, P. V., J. A. N., L. K. S., J. K., B. M., W. C., B. T. S., K. S. S., and J. V. B. contributed to the analysis of data. S. G. T., P. V., D. M. V., L. K. S., E. M., S. L. E., J. K., M. K. J., J. D. G., I. B., A. Avihingsanon, W. M., T. O. J., M. H., K. S. S., A. L. G., W. H. S., J. L., A. C. W., G. V. M., A. D. K., and J. V. B. contributed to the interpretation of data. S. G. T., P. V., and J. V. B. drafted the manuscript. All authors critically reviewed the manuscript and approved the final version.

## Notes

### Competing Interest Statement

The authors have reported the following: S. G. T. reports receiving funding through Leidos subcontract 24X037F. P. V. reports being an employee of Grifols Therapeutics and a manufacturer of the hIVIG Study Drug. T. W. reports being an employee of Grifols Therapeutics. E. M. reports being an employee of Grifols Therapeutics. M. C. W. reports being employed by Douglass Hanly Moir Pathology. R. J. R. reports being supported by National Health and Medical Research Council Investigator Grant (GNT2018222). R. L. D., J. L. H., and P. L. report that this project has been funded in whole or in part with federal funds from the National Cancer Institute, National Institutes of Health, under Contract No. 75N91019D00024. The content of this publication does not necessarily reflect the views or policies of the Department of Health and Human Services, nor does mention of trade names, commercial products, or organizations imply endorsement by the U.S. Government. M. K. J. reports funding from Gilead Sciences, Abbvie, and GlaxoSmithKline with all grant and trial funding paid to her institution. JDG reports a grant from Gilead; contracted research from Gilead, BioVie, Pfizer and Helix, and serving as a consultant or advisory board member for Gilead, Merck and Invivyd, and as a speaker for Gilead, outside the submitted work. G. T. reports having received honorary form Gilead Hellas and grants unrelated to this study and paid to her institution from Gilead Sciences, UCL UK, EU structural funds and National Funds. A. A. P. reports receiving funding from the UK Medical Research Council. L. C. reports funding from Gilead Sciences and MERCK with all trial funding paid to their institution. K. S. S. reports being currently employed by Generate:Biomedicines with all manuscript review work being completed while they were employed by NIAID. A. L. G. reports that their participation in this work was funded entirely by the US National Institutes of Health (NIH), National Institute of Allergy and Infectious Diseases (NIAID), and that the Medical Research Council (MC_UU_00004/05) funded a proportion of their salary during this period. Their institution has received funding from Moderna, Novavax, BioNTech, and other companies to conduct vaccine trials related to respiratory viral infections. A. L. G. attended a Gilead-sponsored meeting in Madrid in 2024 focused on COVID-19 and respiratory viral infections. They are named as an inventor on a patent covering a promoter construct used in ChAdOx1-based vaccines, including ChAdOx1-nCoV-19, and may receive a share of royalty income paid to the University of Oxford from sales of this vaccine by AstraZeneca and its sublicensees under the University’s revenue-sharing policy. A. L. G. also serves as Vice President of the British Infection Association, a UK-based charitable professional organization, and holds shares through investment portfolios, including a pension. J. L. reports receiving funds from the Danish National Research Foundation (award 126). G. V. M. reports grant funding from GSK, advisory board participation for GSK and Pfizer, travel support and speaker fees from Pfizer, and funding through an NHMRC Investigator Grant. A. D. K. reports receiving funding through NHMRC and MRFF. J. D. N. reports receiving funding through NIH NIAID. None declared (A. Aggarwal, M. A., C. D. M., A. M., D. M. V., G. C., J. A. N., L. K. S., S. L. E., E. M., A. N. G., J. K., V. S., B. M., M. R. H., W. C., B. T. S., V. N., A. H., I. B., A. Avihingsanon, W. M., M. C., J. L., R. P., T. O. J., M. H., P. G. F., L. W., E. S. H., W. H. S., S. L. P., A. C. W., C. R., H. C. L., J. V. B.).

### Clinical Trial

NCT04910269

### Author Declarations

University of New South Wales ethics Approval IRECS5100

## CITATIONS

1. Akerman A, Fichter C, Milogiannakis V, et al. Cross-sectional and longitudinal genotype to phenotype surveillance of SARS-CoV-2 variants over the first four years of the COVID-19 pandemic. EBioMedicine 2024; 110: 105415.

2. Abraham J. Passive antibody therapy in COVID-19. Nat Rev Immunol 2020; 20(7): 401–3.

3. Dougan M, Nirula A, Azizad M, et al. Bamlanivimab plus Etesevimab in Mild or Moderate Covid-19. N Engl J Med 2021; 385(15): 1382–92.

4. Balachandran H, Phetsouphanh C, Agapiou D, et al. Maintenance of broad neutralizing antibodies and memory B cells 1 year post-infection is predicted by SARS-CoV-2-specific CD4+ T cell responses. Cell Rep 2022; 38(6): 110345.

5. Planas D, Saunders N, Maes P, et al. Considerable escape of SARS-CoV-2 Omicron to antibody neutralization. Nature 2022; 602(7898): 671–5.

6. Weinreich DM, Sivapalasingam S, Norton T, et al. REGEN-COV Antibody Combination and Outcomes in Outpatients with Covid-19. N Engl J Med 2021; 385(23): e81.

7. Estcourt LJ, Cohn CS, Pagano MB, et al. Clinical Practice Guidelines From the Association for the Advancement of Blood and Biotherapies (AABB): COVID-19 Convalescent Plasma. Ann Intern Med 2022; 175(9): 1310–21.

8. Alemany A, Millat-Martinez P, Corbacho-Monne M, et al. High-titre methylene blue-treated convalescent plasma as an early treatment for outpatients with COVID-19: a randomised, placebo-controlled trial. Lancet Respir Med 2022; 10(3): 278–88.

9. Gharbharan A, Jordans C, Zwaginga L, et al. Outpatient convalescent plasma therapy for high-risk patients with early COVID-19: a randomized placebo-controlled trial. Clin Microbiol Infect 2023; 29(2): 208–14.

10. Korley FK, Durkalski-Mauldin V, Yeatts SD, et al. Early Convalescent Plasma for High-Risk Outpatients with Covid-19. N Engl J Med 2021; 385(21): 1951–60.

11. Halfmann PJ, Iida S, Iwatsuki-Horimoto K, et al. SARS-CoV-2 Omicron virus causes attenuated disease in mice and hamsters. Nature 2022; 603(7902): 687–92.

12. Libster R, Perez Marc G, Wappner D, et al. Early High-Titer Plasma Therapy to Prevent Severe Covid-19 in Older Adults. N Engl J Med 2021; 384(7): 610–8.

13. Focosi D, McConnell S, Casadevall A, Cappello E, Valdiserra G, Tuccori M. Monoclonal antibody therapies against SARS-CoV-2. Lancet Infect Dis 2022; 22(11): e311–e26.

14. Abayasingam A, Balachandran H, Agapiou D, et al. Long-term persistence of RBD(+) memory B cells encoding neutralizing antibodies in SARS-CoV-2 infection. Cell Rep Med 2021; 2(4): 100228.

15. Barnette D, Roth NJ, Hotta J, et al. Pathogen safety profile of a 10% IgG preparation manufactured using a depth filtration-modified process. Biologicals 2012; 40(4): 247–53.

16. Lebing W, Remington KM, Schreiner C, Paul HI. Properties of a new intravenous immunoglobulin (IGIV-C, 10%) produced by virus inactivation with caprylate and column chromatography. Vox Sang 2003; 84(3): 193–201.

17. Grifols Therapeutics LLC. Gamunex-C [Immune Globulin Injection (Human) 10% Caprylate/Chromatography Purified]-Package Insert. Research Triangle Park, NC; 2020.

18. Vandeberg P, Cruz M, Diez JM, et al. Production of anti-SARS-CoV-2 hyperimmune globulin from convalescent plasma. Transfusion 2021; 61(6): 1705–9.

19. Aggarwal A, Stella AO, Walker G, et al. Platform for isolation and characterization of SARS-CoV-2 variants enables rapid characterization of Omicron in Australia. Nat Microbiol 2022; 7(6): 896–908.

20. Akerman A, Milogiannakis V, Jean T, et al. Emergence and antibody evasion of BQ, BA.2.75 and SARS-CoV-2 recombinant sub-lineages in the face of maturing antibody breadth at the population level. EBioMedicine 2023; 90: 104545.

21. McCallum M, Case JB, Brown JT, et al. TMPRSS2-mediated coronavirus spike activation and inhibition. Nat Struct Mol Biol 2026.

22. Aggarwal A, Ognenovska S, Ison T, et al. Replication of SARS-CoV-2 Omicron lineages is defined by TMPRSS2 use in environments where ACE2 is complexed with solute carriers SLC6A19 and SLC6A20. bioRxiv 2025: 2025.07.07.663433.

23. Aggarwal A, Ognenovska S, Ison T, et al. Proteolytic control of the SARS-CoV-2 furin cleavage site defines the phenotypic evolution from the pandemic to endemic state. bioRxiv 2026: 2026.09.23.753140.

24. Tea F, Ospina Stella A, Aggarwal A, et al. SARS-CoV-2 neutralizing antibodies: Longevity, breadth, and evasion by emerging viral variants. PLoS Med 2021; 18(7): e1003656.

25. Broer A, Hu Z, Kukulowicz J, et al. Cryo-EM structure of ACE2-SIT1 in complex with tiagabine. J Biol Chem 2024; 300(9): 107687.

26. Broer S. Apical transporters for neutral amino acids: physiology and pathophysiology. Physiology (Bethesda) 2008; 23: 95–103.

27. Heurich A, Hofmann-Winkler H, Gierer S, Liepold T, Jahn O, Pohlmann S. TMPRSS2 and ADAM17 cleave ACE2 differentially and only proteolysis by TMPRSS2 augments entry driven by the severe acute respiratory syndrome coronavirus spike protein. J Virol 2014; 88(2): 1293–307.

28. O’Toole A, Pybus OG, Abram ME, Kelly EJ, Rambaut A. Pango lineage designation and assignment using SARS-CoV-2 spike gene nucleotide sequences. BMC Genomics 2022; 23(1): 121.

29. O’Toole Á, Scher E, Rambaut A. pango-designation: repository for suggesting new lineages that should be added to the current Pango nomenclature. In: cov l, editor.: cov-lineages; 2021.

30. Willett BJ, Grove J, MacLean OA, et al. SARS-CoV-2 Omicron is an immune escape variant with an altered cell entry pathway. Nat Microbiol 2022; 7(8): 1161–79.

31. Kozlov M. Omicron overpowers key COVID antibody treatments in early tests. Nature 2021.

32. Young EL. Cecret: a Nextflow workflow for SARS-CoV-2 assembly and lineage assignment. Utah Public Health Laboratory (UPHL-BioNGS); 2021.

33. Zhbannikov IY, Hunter SS, Foster JA, Settles ML. SeqyClean: A Pipeline for High-throughput Sequence Data Preprocessing. Proceedings of the 8th ACM International Conference on Bioinformatics, Computational Biology, and Health Informatics. Boston, Massachusetts, USA: Association for Computing Machinery; 2017. p. 407–16.

34. Li H, Durbin R. Fast and accurate short read alignment with Burrows-Wheeler transform. Bioinformatics 2009; 25(14): 1754–60.

35. Grubaugh ND, Gangavarapu K, Quick J, et al. An amplicon-based sequencing framework for accurately measuring intrahost virus diversity using PrimalSeq and iVar. Genome Biol 2019; 20(1): 8.

36. Li H, Handsaker B, Wysoker A, et al. The Sequence Alignment/Map format and SAMtools. Bioinformatics 2009; 25(16): 2078–9.

37. O’Toole A, Scher E, Underwood A, et al. Assignment of epidemiological lineages in an emerging pandemic using the pangolin tool. Virus Evol 2021; 7(2): veab064.

38. Ramakrishnan MA. Determination of 50% endpoint titer using a simple formula. World J Virol 2016; 5(2): 85–6.

39. Rockett RJ, Arnott A, Lam C, et al. Revealing COVID-19 transmission in Australia by SARS-CoV-2 genome sequencing and agent-based modeling. Nat Med 2020; 26(9): 1398–404.

40. Group IS. Hyperimmune immunoglobulin for hospitalised patients with COVID-19 (ITAC): a double-blind, placebo-controlled, phase 3, randomised trial. Lancet 2022; 399(10324): 530–40.

41. Amarilla AA, Sng JDJ, Parry R, et al. A versatile reverse genetics platform for SARS-CoV-2 and other positive-strand RNA viruses. Nat Commun 2021; 12(1): 3431.

